# Anticholinergic Prescribing Before and After Dementia Diagnosis and the Impact of Enhanced Memory Service Documentation: Analysis of Linked Prescribing and Electronic Health Records

**DOI:** 10.64898/2026.12.18.26370867

**Authors:** Katrina Davis, Lauren Bell, Delia Bishara, Christoph Mueller, Justin Sauer, Robert Stewart

**Author notes:** Correspondence: Katrina Davis, King’s College London.

## Abstract

**Background:** Many anticholinergic medications can have adverse effects on cognition. The anticholinergic effect on cognition (AEC) scale gives a score that quantifies prescribing of such medications. From 2016, some memory services in south London, UK, implemented routine documentation of the AEC score during patient assessments, and advice to the GP if AEC was high (overall AEC 3+ or a medication AEC scoring 2+).

**Aim:** Use a cohort study to (i) describe the patterns of prescribing of AEC medications before and after dementia diagnosis in a cohort of patients, (ii) assess whether the practice of documentation and advice (the “intervention”) reduced the AEC score for people diagnosed with dementia.

**Methods:** We studied AEC prescribing in people with a dementia diagnosis in Lambeth DataNet (a primary care database in Lambeth, London UK) and Clinical Record Interactive Search (mental health electronic health records) in the 12-6 months before to 6-12 months after diagnosis in 2012-2024. Change in AEC scores between these periods was compared in a group receiving the intervention and two control groups (early and non-memory clinic) in a difference in difference design, giving an average treatment effect in the treated (ATT).

**Results:** Our sample contained 2880 people with dementia. (i) High AEC prescribing was present in 14%. Amitriptyline the most common AEC medication. Average AEC score changed little, although this hid both decreases and increases. Mirtazapine was the most commonly started. (ii) The intervention group showed no significant difference from the control groups. In the subgroups with high AEC there was no difference between the intervention group and ‘early’ (ATT -0.004, p=0.989) but performed slightly worse compared to ‘non-memory clinic’ with a group a 0.758 smaller reduction in AEC score (p=0.0453).

**Discussion:** Routine AEC documentation and advice from memory clinics was not found to significantly reduce subsequent average AEC scores. However, the context is of complex changes in AEC prescribing occurring around this time, particularly in mental health medications. Development of this intervention should involve engaging primary care to assess and promote its visibility and utility.

## Background

People with dementia are at high risk of adverse outcomes from medications [1, 2]. Medications with anticholinergic properties affect the action of neurotransmitter acetylcholine, sometimes as the desired target and sometimes as an incidental action. Anticholinergic medications are used for a range of purposes, including urinary symptoms, allergies, nausea and vomiting, Parkinsonism, mental health disorders and to cause sedation. Cholinergic networks in the brain are known to be important in alertness and cognition [3] and a target for cholinesterase inhibitors, which give symptomatic improvement in some dementias, whose action anticholinergic medication blocks. Anticholinergic medication, particularly those that cross the blood-brain barrier, have been associated with hospitalisation and mortality in people with dementia [4, 5].

The anticholinergic burden specific to the brain and cognition is measured by the Anticholinergic Effect on Cognition (AEC) scale. The scale provides a score and can be calculated using the Medichec website or mobile app. Each medication is assigned a score (of 0, 1, 2 or 3), depending on its affinity for muscarinic receptors, its ability to enter the brain, and reported effects on cognition. By summing the AEC scores of all medications taken, an overall AEC score can be calculated [6]. The National Institute of Health and Care Excellence (NICE) guidelines for England and Wales recommend that the anticholinergic burden is measured and kept to a minimum in people with dementia [7]. Policies and practices that reduce anticholinergic burden could reduce the risk of people with dementia experiencing adverse events, and benefit the healthcare system.

In the NHS in England, assessment for a diagnosis of dementia is usually carried out in multidisciplinary memory services, but can also be made elsewhere, with the general practitioner (GP) in primary care retaining overall care of their patient. NICE recommends that there is a review in primary care within six months of a patient receiving a diagnosis of dementia, with a medication review [7].

### The Intervention

In four boroughs of London, memory assessment services are provided by South London and Maudsley NHS Mental Health Trust (SLaM), a large provider of mental health and dementia care in England. When memory clinics in SLaM complete their assessment, they write to a patient’s GP with a summary and diagnosis. The AEC documentation intervention in SLaM memory services aims to influence the prescribing of AEC medication, protecting people vulnerable to cognitive side-effects. It was introduced between late 2016 and end 2018. The intervention comprised a calculation of AEC scores during memory service assessments, documentation in the GP summary, including advice for primary care to review medications when AEC burden was high, defined as overall AEC score 3+ or an individual medication scoring 2+[6]. The advice added to the assessment summary to the GP was: ‘we recommend that the following drugs be reviewed so as to reduce the anticholinergic burden on cognition…’. The intended outcome depends on the AEC score and advice being picked up by the GP or wider primary care team, and changes in prescribing to bring down the AEC score, as shown in Figure 1.

**Figure 1.**
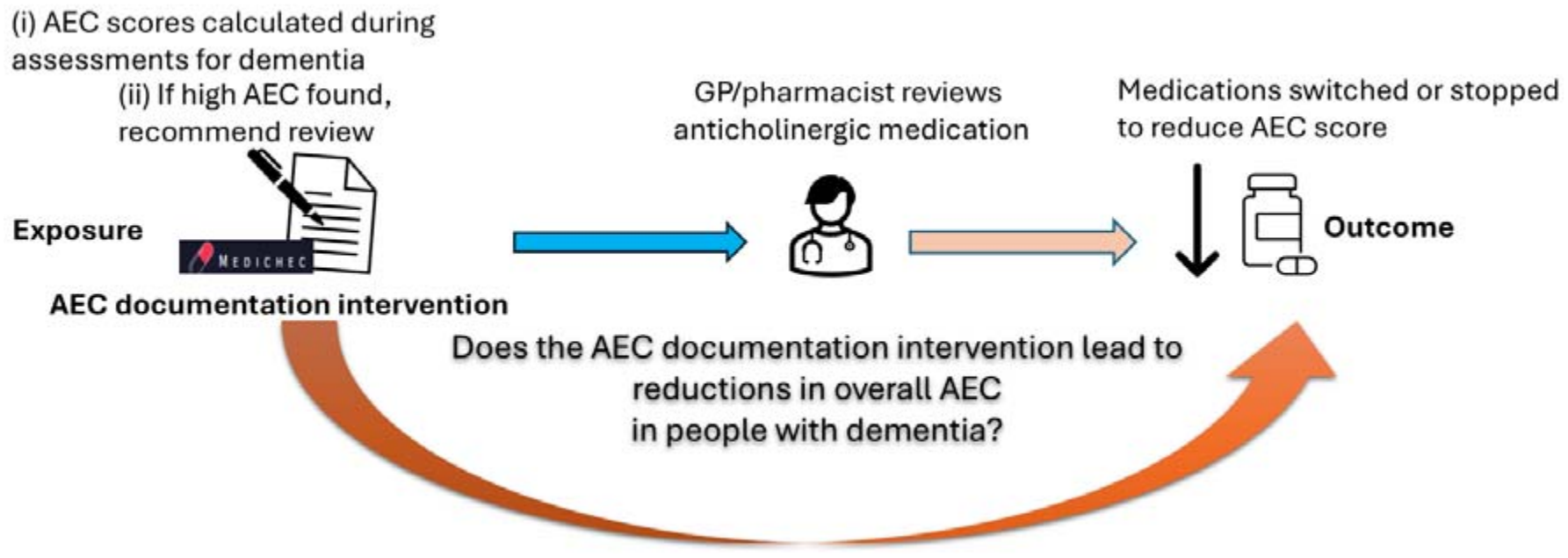
Study hypothesis, showing exposure and outcome (AEC = anticholinergic effect on cognition, GP = general practitioner)

### Aim

Using a longitudinal cohort study in which the same individuals were observed in two prescribing windows, one before and one after dementia diagnosis:

- describe the AEC score changes, including inter-individual change and the medications prescribed.
- evaluate whether people exposed to the intervention on AEC prescribing have a lower overall AEC score after dementia diagnosis than if they had not been exposed, using causal analysis to estimate the average treatment effect in the treated (ATT).

## Method

### Data Sources

The Clinical Record Interactive Search (CRIS) platform enables researcher access to pseudonymized structured and free text data from South London and Maudsley (SLaM) Electronic Health Records (EHR) [8]. SLaM provides dementia and mental health care for around 1.3m residents of four London boroughs. CRIS only has medication details for the times when a person is a patient at SLaM. Therefore, to address longitudinal prescribing that may go outside of those times, linkage to primary care is necessary [9].

Primary care data came from Lambeth DataNet (LDN), which covers around 405,000 people registered with a GP in Lambeth, a socially and ethnically diverse London borough [10] containing approximately a quarter of SLaM’s catchment population. All GP practices in Lambeth provide deidentified structured data from their EHRs representing more than two decades of service provision [9, 10]. Individuals in CRIS and LDN are securely linked on their NHS number by the CRIS Data Linkage Service, producing a linked dataset on a project-specific basis, with further extraction possible.

### Cohort

The target population was defined as people with older-onset dementia who received care from mental health and dementia services 2012-2024. We used both CRIS and LDN records in an algorithm (see Appendix 1) to identify dementia diagnoses with the ICD-10 and Read code lists for dementia, as previously described and deployed [9, 11], limiting to patients who had a first documented diagnosis (FDD) of dementia when at least 65 years of age and when registered with a Lambeth GP. We excluded those who had not been seen by SLaM, or had less than one year of follow-up due to FDD after 09/02/2024 or death within 366 days of being diagnosed.

### Exposure to the Intervention

The AEC documentation intervention was implemented in some clinics in the memory assessment service from October 2016, and it became universal across all memory clinics in SLaM by the end of 2018. An audit showed that, in two clinics where this intervention was in place as part of their memory assessment, 85% of those with high AEC had this correctly conveyed to their GP [6], suggesting a reliable implementation. Since the AEC documentation intervention is sent to the GP at the same time as the diagnosis, we use the FDD as a proxy for the date of the intervention. Therefore people with FDD since 2019 seen by the memory assessment services (‘memory clinic’) are classified as exposed. The exposed and control non-exposed groups are shown in Figure 2. The intervention group was defined by FDD date and clinic use a ‘team’ code in CRIS corresponding to a memory clinic in SLaM. This was compared to (i) control group ‘early’ that had a memory clinic code but with an FDD prior to implementation and (ii) control group ‘external’ that had the same date limits as the AEC documentation group, but without a memory clinic code. Some of the cohort extracted were not in any of the three analytic groups.

**Figure 2.**
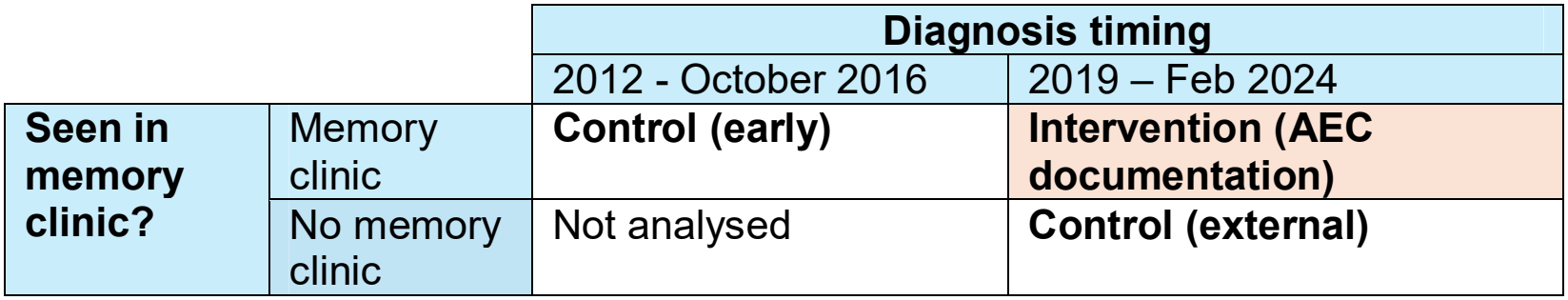
Groups for contrast in difference in differences design Each analytic group had a subgroup of people with high AEC, defined based on who would have been eligible for advice in the intervention according to prescribing records (see in Outcome).

### Measures

The derivation of all variables is shown in Supplementary Table S1. In brief, demographic covariates considered were age at diagnosis and sex. Dementia-related covariates were primarily from CRIS, including dementia subtypes, severity rating closest to FDD, and difficulty of activities of daily living rating closest to FDD. To account for physical health up to the diagnosis of dementia, we used the Charlson comorbidity index [12] (excluding dementia) from primary care codes, documented falls, and number of GP contacts in last two years (above or below median), all from LDN. See also ‘missing data’ below.

### Outcome

We defined change in overall AEC as shown in Figure 3. Prescription issue records were extracted from LDN for two windows: one 12-6 months pre-diagnosis (−12 to -6); one 6-12 months post-diagnosis (+6 to +12), representing “before” and “after” diagnosis. The AEC score for each medication prescribed in a block was summed to give the overall AEC.

**Figure 3.**
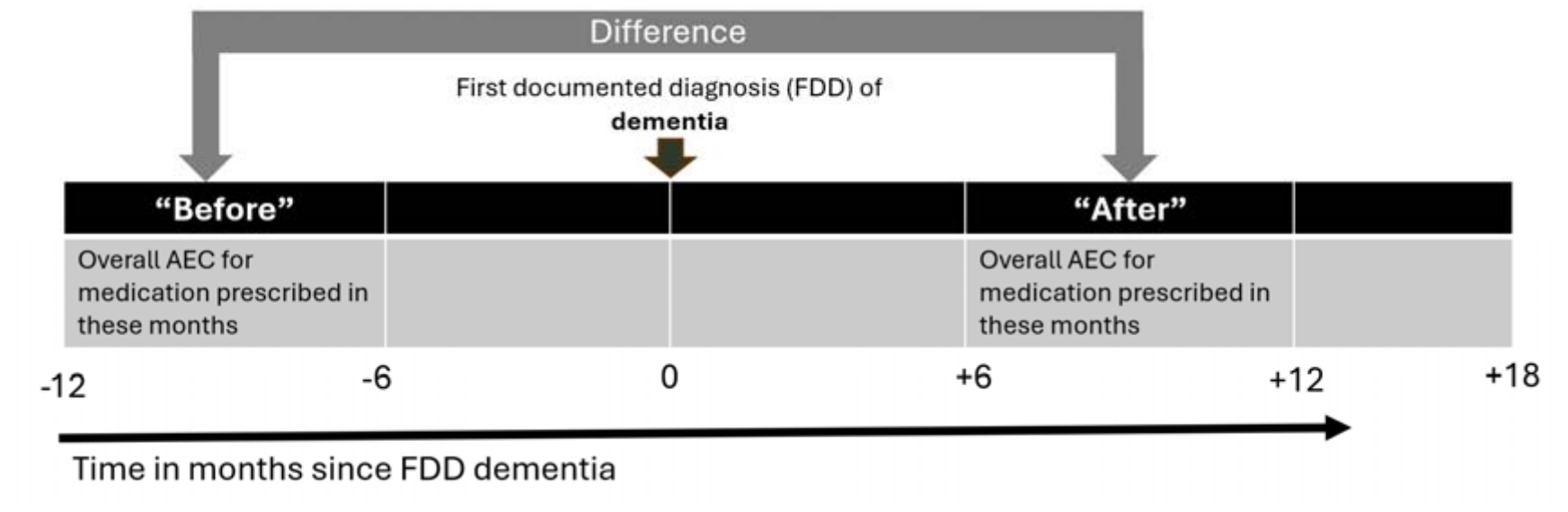
Demonstrating the calculation of overall AEC in six-month blocks around the dementia diagnosis (and point of intervention if given), and designation of ’before’ and ’after’ blocks.

We designated those with overall AEC 3+ or a single medication 2+ in the “before” block as “high AEC”, who would have received advice if they were in the intervention group.

### Causal Model and Assumptions

The effect of the AEC documentation intervention on the AEC score is potentially confounding by clinical factors and the era of diagnosis, as shown in Appendix 2, where the consideration of the causal model and assumptions can be found. The change in overall AEC around the time of the diagnosis could have less confounding, as clinical factors and era would not selectively affect that specific time, whereas the intervention does. A difference in difference (DiD) comparison is possible by contrasting the change in AEC between the intervention and a control group, which allows an estimation of the ATT. The assumptions underlying the DiD analysis are consistency, positivity, ignorability, non-interference, stable treatment and parallel trends. A plot to assess parallel trends is shown in Appendix 1. The ATT for the subgroup with “high AEC” in the ‘before’ period better met these assumptions, and was therefore our primary outcome.

### Missing data

Missingness in dementia severity, dementia subtype and ADL difficulties was anticipated due to incomplete assessment or documentation in the CRIS record, and this is unlikely to be at random. A ‘missing’ status was used to include these (shown in Table 1). Missing Read codes for comorbidities or falls may have led to under-estimation of these. For prescribing, absence of an issued prescription in LDN is presumed to be absence of any prescription, but this may not be true if someone had moved away or had a prolonged stay in hospital.

**Table 1.** Characteristics of cohort and analysis groups, with comparison by standardised mean difference (SMED)

|  |  | **Analysis Groups** |  |  | **Comparison** |  |  |  |
|  | **Overall (descriptive)** | **external** (control group) | **early** (control group) | **Interven-tion group** | **Intervention vs external** |  | **Intervention vs early** |  |
|---|---|---|---|---|---|---|---|---|
| n | 2880<sup>b</sup> | 311 | 850 | 821 | SMD | (a) | SMD | (a) |
| **Memory clinic (%)** | 2045 (71.0) | no | yes | yes |  |  |  |  |
| era (%) |  |  |  |  |  |  |  |  |
| early (2012-2016) | 1277 (44.3) |  | **x** |  |  |  |  |  |
| mid (2016-2018) | 471 (16.4) |  |  |  |  |  |  |  |
| late (2019-2024) | 1132 (39.3) | **x** |  | **x** |  |  |  |  |
| **Personal characteristics** |  |  |  |  |  |  |  |  |
| **age groups (%)** |  |  |  |  |  | - |  | ** |
| 65 to 74 | 533 (18.5) | 70 ( 22.5) | 123 (14.5) | 160 ( 19.5) | 0.074 |  | 0.133 |  |
| 75 to 84 | 1351 (46.9) | 133 ( 42.8) | 428 (50.4) | 373 ( 45.4) | 0.052 |  | 0.100 |  |
| 85 to 94 | 933 (32.4) | 97 ( 31.2) | 287 (33.8) | 270 ( 32.9) | 0.036 |  | 0.019 |  |
| 95+ | 63 ( 2.2) | 11 ( 3.5) | 12 ( 1.4) | 18 ( 2.2) | 0.078 |  | 0.060 |  |
| **sex = M (%)** | 1159 (40.2) | 142 ( 45.7) | 318 (37.4) | 331 ( 40.3) | 0.109 | - | 0.060 | - |
| **Not smoking (%)** | 2582 (89.7) | 275 ( 88.4) | 750 (88.2) | 761 ( 92.7) | 0.147 | ** | 0.154 | *** |
| **Dementia factors** |  |  |  |  |  |  |  |  |
| **Subtype (%)** |  |  |  |  |  | *** |  | *** |
| Alzheimer’s disease | 2087 (72.5) | 163 ( 52.4) | 679 (79.9) | 713 ( 86.8) | 0.806 |  | 0.186 |  |
| vascular/mixed dementia | 387 (13.4) | 62 ( 19.9) | 111 (13.1) | 52 ( 6.3) | 0.412 |  | 0.231 |  |
| other dementia | 118 ( 4.1) | 19 ( 6.1) | 21 ( 2.5) | 27 ( 3.3) | 0.133 |  | 0.048 |  |
| unspecified | 288 (10.0) | 67 ( 21.5) | 39 ( 4.6) | 29 ( 3.5) | 0.566 |  | 0.056 |  |
| **Severity (%)** |  |  |  |  |  | *** |  | - |
| mild | 1110 (38.5) | 75 ( 24.1) | 344 (40.5) | 379 ( 46.2) | 0.476 |  | 0.115 |  |
| mod | 640 (22.2) | 55 ( 17.7) | 199 (23.4) | 179 ( 21.8) | 0.103 |  | 0.038 |  |
| severe | 621 (21.6) | 61 ( 19.6) | 185 (21.8) | 162 ( 19.7) | 0.003 |  | 0.052 |  |
| missing | 509 (17.7) | 120 ( 38.6) | 122 (14.4) | 101 ( 12.3) | 0.633 |  | 0.062 |  |
| **General health** |  |  |  |  |  |  |  |  |
| **GP contact high (%)<sup>c</sup>** | 1502 (52.2) | 184 ( 59.2) | 405 (47.6) | 462 ( 56.3) | 0.059 | - | 0.175 | *** |
| **Difficulty in ADLs** (mean (SD))<sup>d</sup> | 1.63 (1.11) | 1.98 (1.19) | 1.54 (1.01) | 1.32 (1.10) | 0.576 | *** | 0.208 | *** |
| **Comorbidity Index score** (mean (SD))<sup>e</sup> | 2.70 (2.32) | 2.75 (2.42) | 2.74 (2.29) | 2.75 (2.36) | 0.004 | - | 0.000 |  |
| **Hx of falls (%)** | 917 (31.8) | 122 ( 39.2) | 240 (28.2) | 268 ( 32.6) | 0.138 | ** | 0.096 | * |

Colour coding of standardised mean differences (SMD) based on conventional balance assessment (SMD > 0.1 = imbalance, SMD > 0.2 = severe imbalance)
(a) significant difference of variable between groups based on chisq for categorical and student t-test for continuous:  - = p>0.1,  \* = p<0.1,  \*\* = p<0.05,  \*\*\* = p<0.01
b) not all of cohort is in an analysis group
c) contact in two years before FDD above median for cohort (25)
d) HoNOS subscale, higher is more difficulty
e) Modified Charlson Comorbidity Index (excluding dementia) for conditions dated pre FDD

## Analysis

### Longitudinal Prescribing

Patterns in AEC prescribing for the overall cohort were described using a visual representation of the change of AEC score between timepoints and a tabulation of the medications contributing to the AEC score before and after diagnosis, with one prescription within the six-month window being counted as positive. The medications were also categorised into classes: predominantly mental health (non-tricyclic antidepressants, anti-psychotics, and benzodiazepines); predominantly physical health (bladder medication, prednisolone, quinine and anti-emetics); mixed use (tricyclics and antihistamines). These were summarised using (i) proportion of cohort AEC burden or (ii) patient prescriptions, the sum of the number of patients prescribed each medication in the group.

### Intervention Evaluation

The AEC documentation intervention group and control groups (early and external) were compared in personal characteristics, dementia factors and general health using t-tests for continuous and chi-squared for categorical variables. The proportion with an AEC score of 3+ and average change in AEC score between before and after was calculated in each group. The group of interest for the primary analysis was those patients with a “high AEC” score in the ‘before’ period.

We tested the hypothesis that the patients exposed to the AEC documentation intervention had a significantly better change in AEC score than they would have had if they had been in either of the control groups, a negative ATT significantly different to zero (p<0.05). A DiD approach was taken, with AEC score difference between the “before” and “after” periods (time), and the difference between the intervention group and each control group. ATT is the DiD coefficient, the interaction between *time* and *group* variables in a linear regression model of AEC score [13]. To account for the repeated measures (before and after) in the analysis, we used participant-level cluster-robust, heteroskedasticity-consistent standard errors, utilising the R “sandwich” package [14].

Sensitivity analyses also tested whether clinical features were ignorable by the addition of potential confounders – these included sex and dementia subtype in all cases, plus any factors that were significantly different when comparing the groups under comparison (p<0.05).

### Ethics and data availability

CRIS-SLaM, including linkage to Lambeth DataNet and HES, has received ethical approval (Oxford Research Ethics Committee C, reference 18/SC/0372) as an anonymized data resource that does not require individual patient consent, with opt out available for individual patients. This project was approved by the CRIS oversight committee (18-109). The anonymized linked dataset and full-text extracts for internal precision were produced by the CRIS data linkage service[13] about 02/11/2022, in collaboration with the senior authors, so that further extraction was possible. Authors had no access to information to identify individuals.

The data are available at CRIS at South London and Maudsley BRC hub, but restrictions apply for confidentiality reasons, see https://www.maudsleybrc.nihr.ac.uk/facilities/clinical-record-interactive-search-cris/information-for-researchers/

## Results

We included 2880 patients with a Lambeth GP who had been seen by SLaM and had a valid FDD between 2012 and 2024, aged at least 65. We followed each from one year prior to their diagnosis to one year after. Most had dementia documented in both primary care and specialist care electronic records (2356; 82%). A flow chart of inclusion is shown in Figure 4.

**Figure 4.**
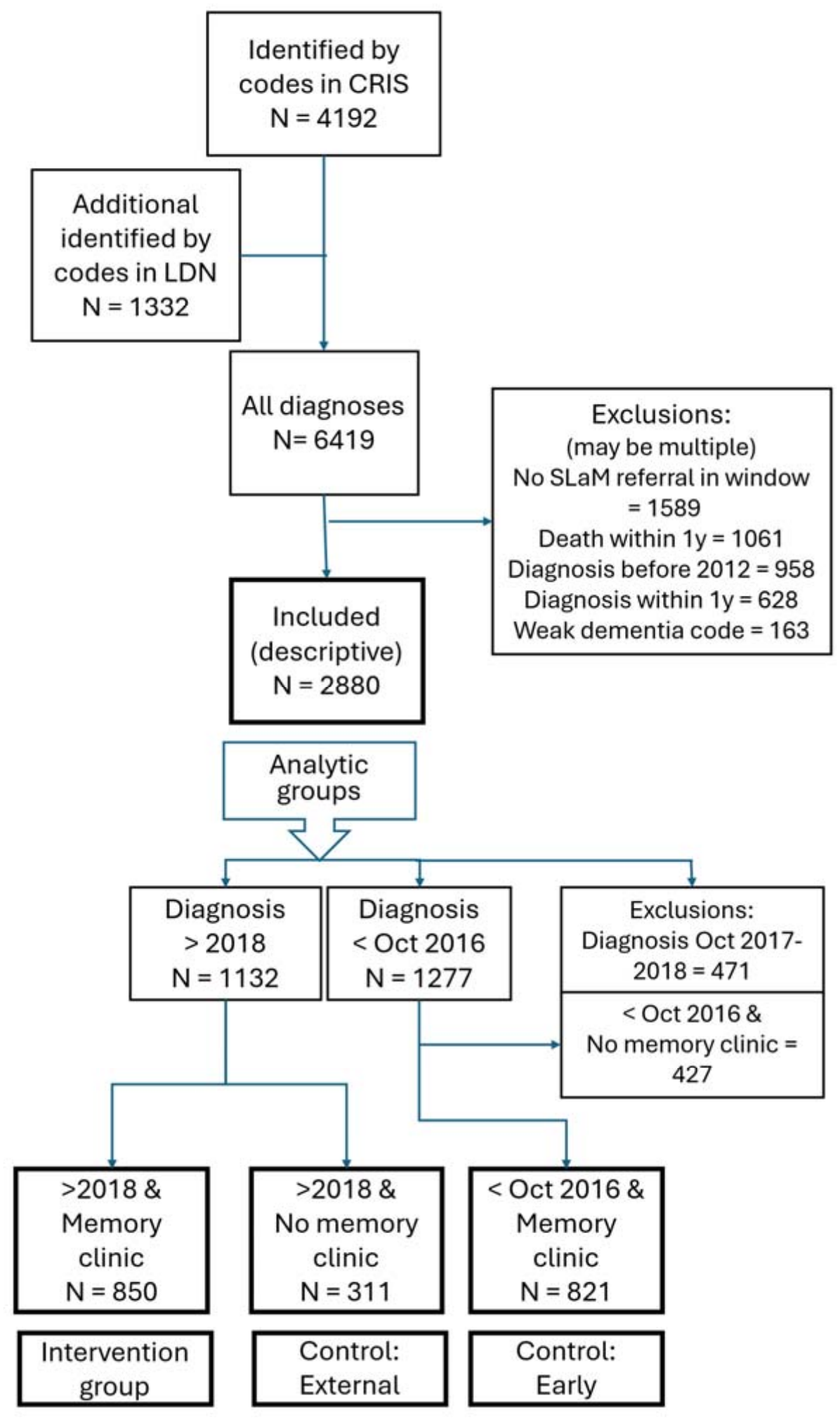
A flow chart of included people with dementia, including subgroups for further analysis The characteristics of the full cohort (n=2880) and the analytic groups are shown in Table 1. The most common age group at diagnosis was 75 to 84 years, 60% were female, and the sample had a mean comorbidity score of 2.7 (SD 2.3). Dementia severity at diagnosis was mild 39%, moderate 22% and severe 22% (missing in 18%).

**Figure 5.**
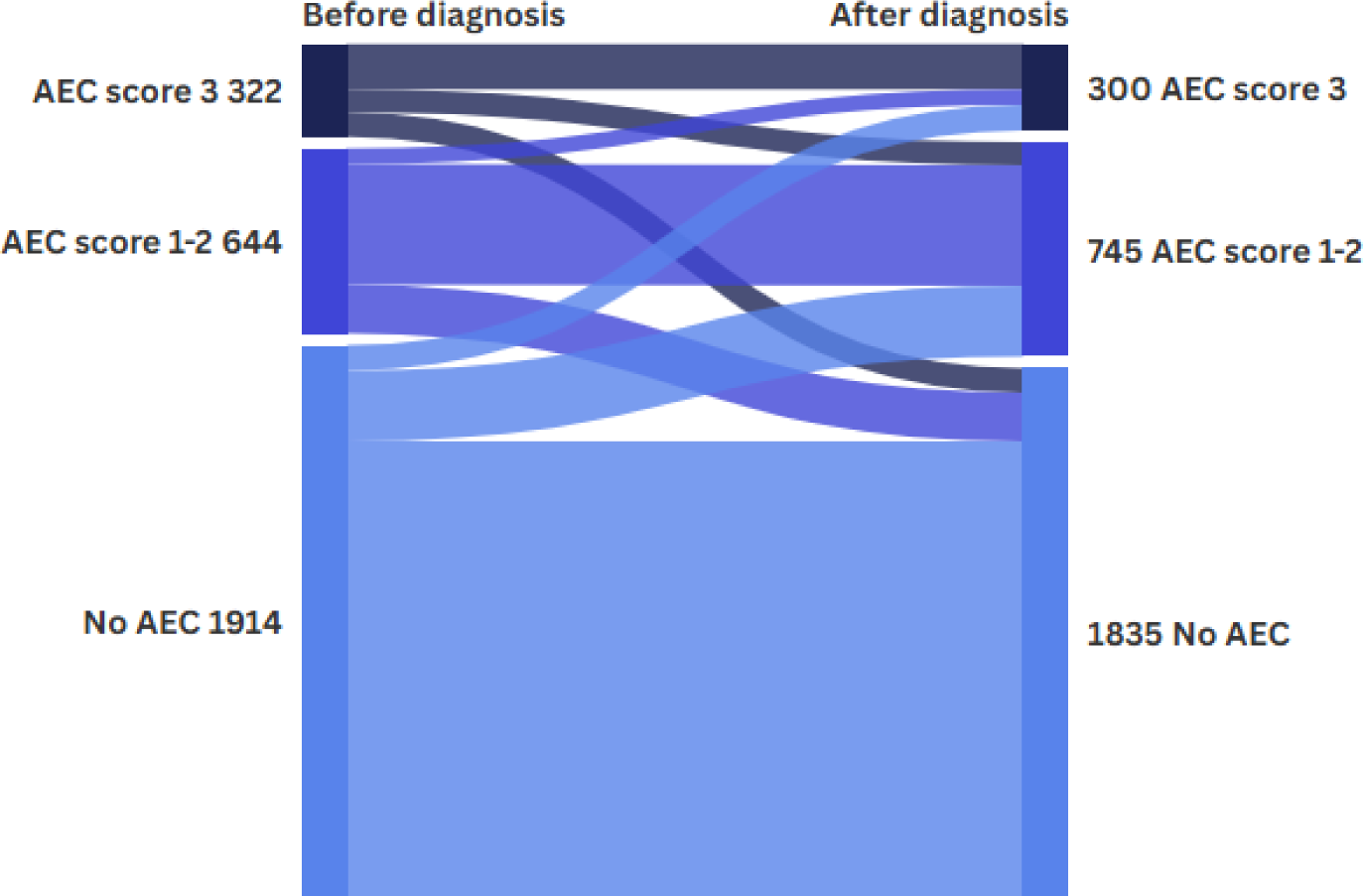
An alluvial plot showing flow of patients between AEC scoring categories

### AEC prescribing

From the descriptive cohort (n=2880), Figure 6 shows that in the period 6-12 months before diagnosis 966 (34%) received at least one medication with an AEC score, and 322 (11%) had an AEC score of 3 or more. In the period 6-12 months after diagnosis 1045 (36%) received at least one AEC medication, and 303 (10%) scored 3 or more. Mean change was negligible, at +0.01 (SD 1.23). However, individuals had changes in their AEC score between before and after periods of between -10 and +7.

Of the 322 patients scored 3+ in the “before” period, 197 (61%) of these decreased their AEC score by the “after” period, and most of these (n=162) no longer scored 3+ on AEC. However, 88 people who scored 0 before diagnosis and 55 who scored 1-2 in the before diagnosis period increased their AEC score to 3+, giving the overall picture of no change.

Of the cohort, 402 (14%) met the criteria for “high AEC” advice ‘before’. As shown in Supplementary Table 2, they were significantly more likely to have vascular dementia, be female and have worse general health. Notably they were also less likely to have been seen by the memory services.

### AEC medicines

Table 2 compares the prescribing of specific medications before and after diagnosis. Before diagnosis, the most commonly prescribed AEC medication was amitriptyline, prescribed to 142 (5%) of the cohort, accounting for 15% of all medication with AEC, and 21% of the overall AEC score. Next were citalopram, mirtazapine, and sertraline, solifenacin and prednisolone. Among people with an AEC score 3+ before diagnosis, the most commonly prescribed were amitriptyline, mirtazapine (in combination with others) and oxybutynin. After diagnosis, mirtazapine was the most common in the whole cohort, taken by 233 (8%), and amitriptyline dropped to fourth (although still 16% AEC score). Amitriptyline also remained the most common prescription for those with an AEC score of 3+, alongside mirtazapine and, now, promethazine.

**Table 2.**
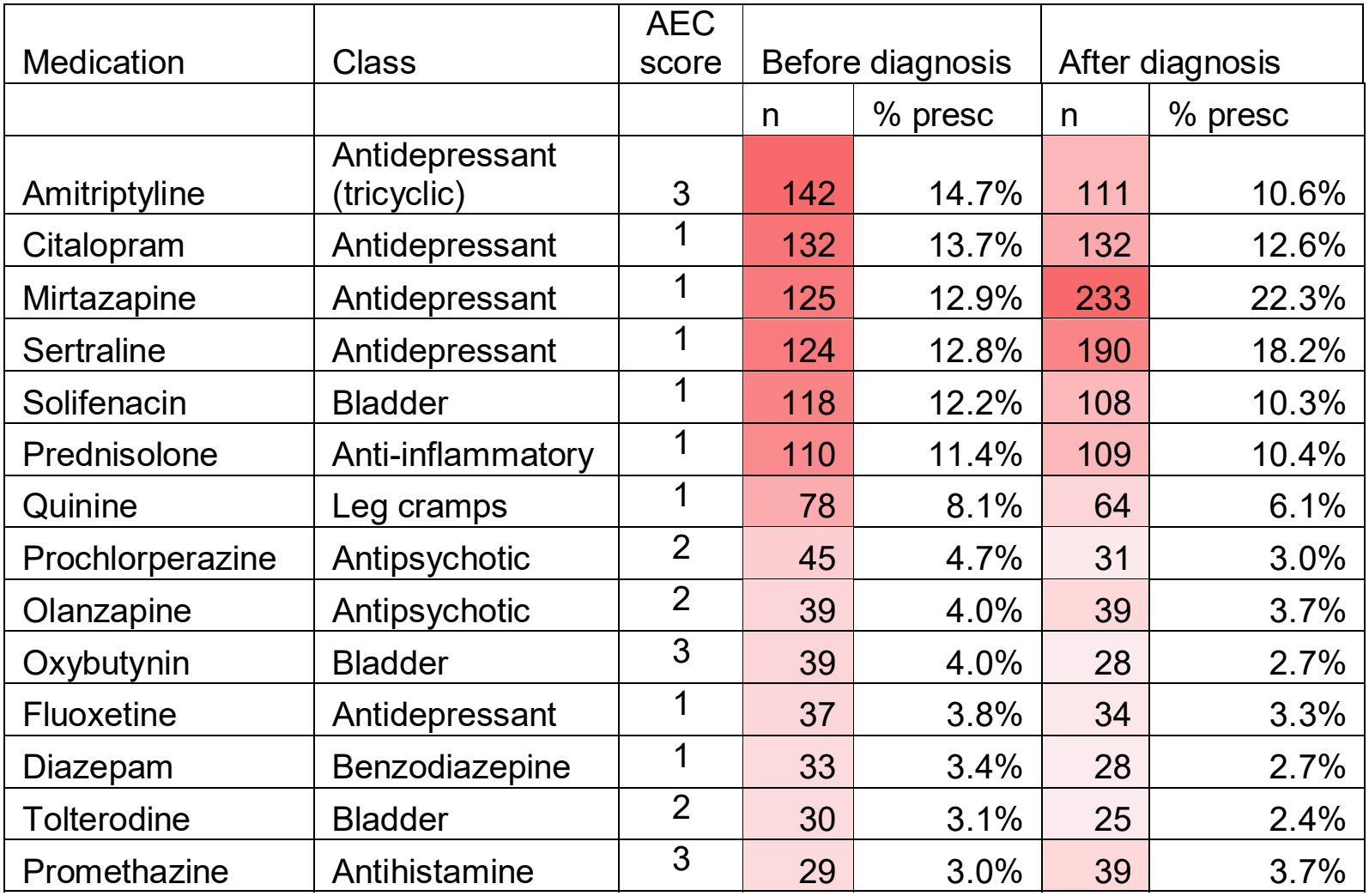
The twelve most commonly prescribed medication scoring on the Anticholinergic Effect on Cognition scale, number of people prescribed, and proportion of those with anticholinergic medication prescribed (966 before, 1045 after) each. Shading represents the number prescribed visually.

In Supplementary Table 3 medication is aggregated by class. Prescription of (non-tricyclic) antidepressants increased by 37% and antipsychotics by 16%, while prescription of bladder medications, quinine and anti-emetics fell. Supplementary Figure S1 compares mental health, physical health and mixed-use medication before and after diagnosis, revealing that physical health and mixed medications decreased slightly, but an increase the number of mental health medications lead. There was minimal change to overall AEC score once the AEC scale strength was taken into account, but the proportion account for by mental health medication rose from 40% to 51%.

### Analytic groups

As shown in Figure 4, not all the cohort was in an analytic group. After splitting by the year of diagnosis (2012-2016 = 44% and 2019-2024 = 39%) and memory clinic appointment (yes = 71%), the groups comprised: intervention group of later memory clinic patients (821, 29%); early control group of early memory clinic patients (850, 30%); external control group of later non-memory clinic patients (311, 11%). Table 1 shows there are several differences in the characteristics between the groups, particularly in dementia subtype (the intervention group had 6.3% vascular subtype, early had 13.1%, external 19.9%) and ADL difficulty (lower mean score in intervention), also smoking, severity and age.

Table 3 shows that the intervention group had a significantly lower average AEC score in the 6-12 month period before diagnosis than either control (p=0.024 with early, p<0.001 with external) and no group had a significant change in AEC score between the before and after diagnosis periods. “High AEC” was found in 79 (10%) of the AEC documentation group, 51 (16%) of external and 117 (14%) of early. Supplementary Table 24 compares patient characteristics in these “high AEC” subgroups. The intervention groups and the external control subgroups differed in dementia subtype and severity, and the intervention and early control subgroups were broadly similar. All high AEC subgroup had a significant (p<0.001) reduction in mean AEC score of between 1.38pts for the early group to 2.14pts for the external group, as shown in Table 3.

**Table 3.** AEC baseline score and changes between (12 to 6 months) ‘before’ and (6 to 12 months) ‘after’ dementia diagnosis by analysis groups, including the subset with high AEC, and the results of the difference in difference analysis using linear regression

|  | **Analysis Groups** |  |  | **Comparison:<br>DiD coefficient (95% CI)** |  |
|  | **external** (control group) | **early** (control group) | **Intervention group** | **Intervention vs external** | **Intervention vs early** |
|---|---|---|---|---|---|
| Memory clinic | no | yes | yes |  |  |
| era | late | early | late |  |  |
| Overall (n) | **311** | **850** | **821** |  |  |
| **Baseline AEC score** |  |  |  |  |  |
| mean (SD) | 0.86 (1.44) | 0.67 (1.29) | 0.54 (1.13) |  |  |
| **AEC score change** |  |  |  |  |  |
| mean (SD) | -0.09 (1.53) | -0.02 (1.18) | +0.04 (1.08) | +0.129 ( -0.06 to +0.31) | +0.061 ( -0.05 to +0.17) |
| High AEC (n) | **51** | **117** | **79** |  |  |
| **Baseline AEC score** |  |  |  |  |  |
| mean (SD) | 3.53 (1.60) | 3.43 (1.32) | 3.33 (1.13) |  |  |
| **AEC score change** |  |  |  |  |  |
| mean (SD) | -2.14 (2.21) | -1.38 (1.77) | -1.48 (1.90) | +0.758 (+0.02 to +1.50) | -0.004 (-0.53 to +0.53) |

DiD = difference in differences

### Estimating ATT

The ATT from the DiD for the “high AEC” subgroups are shown in the lower portion of Table 4, with the more detailed results in the regression outputs in supplementary tables 5-8. The ATT for the intervention subgroup versus the external control subgroup suggests that the intervention group had less of a decline in AEC score, with an ATT of +0.758 points of AEC (95% confidence interval +0.02 to 1.50), that was just significant (p=0.045). The ATT for intervention subgroup versus early control subgroup was close to zero (−0.004, -0.53 to +0.53). Sensitivity analyses including sex, smoking, subtype, severity and GP use for the external subgroup comparison (+0.758, +0.02 to +1.50) and with sex and subtype for the early subgroup comparison (−0.004, -0.53 to +0.53) showed little change of the estimate of ATT.

The ATT from the DiD for the secondary outcome of the entire groups are shown in the upper portion of table 4, with the regressions shown in supplementary tables 9-13. Both showed a small and non-significant ATT favouring control, both with and without covariates. Some other characteristics were found to be significantly associated in the linear regression: age (negative), male sex (negative), vascular subtype (positive), high GP use (positive) and comorbidity score (positive).

## Discussion

We followed 2880 people with a recorded diagnosis of dementia from a period 12 to 6 months pre-diagnosis to a period 6 to 12 months post diagnosis to examine prescribing of medicines that had an anticholinergic effect on the AEC scale [15]. There was little change in the prevalence of AEC medication prescribing or a score of 3+ on the AEC scale, but this was more dynamic than appeared, as most of those initially scoring 3+ decreased their score over the period, while others had increases in their AEC score to make the overall appear static. The biggest single contributor to the AEC score was amitriptyline. Over the period, mirtazapine became the most common AEC medication prescribed. Non-tricyclic antidepressant prescribing increased by 37% and antipsychotics by 16%, while amitriptyline decreased by 18% and bladder meds by 14%.

Our descriptive findings are broadly consistent with previous studies. Other studies (using different anticholinergic scales) have shown both small increases and small decreases in the proportion of people with dementia being prescribed an anticholinergic medication in the year after diagnosis: in a study of 12,167 in Quebec prevalence rose from 21% to 25% in the year after diagnosis [16], in a study of 1,488 people in the USA prevalence rose from 49% to 52% [17], and a study of 67,226 from Sweden found a decrease from 9.4% to 7.5% [18]. The finding of increased prescribing of psychotropic medications was also supported by the Quebec study [16], which found an increase of non-tricyclic antidepressants from 28% to 36% and antipsychotics from 10% to 23%, but no change in tricyclic antidepressants (8%).

In the UK, an audit showed that 16% of those in contact with the mental health services with a diagnosis of dementia had an AEC score of 3+ [19], predominantly from psychotropic medication, with a smaller contribution from bladder meds. Another study from general hospitals showed that, at discharge, psychotropics made up 74% of anticholinergics prescribed, particularly mirtazapine, sertraline and amitriptyline. It is notable that many of the medications that increased in our cohort are sedative (mirtazapine, quetiapine, promethazine, etc.) and can be given to improve sleep (and in some cases appetite) to help people with dementia and their carers [20, 21]. This prominence of psychotropics suggests that one contributor to the sustained AEC burden in people with dementia is mental health needs, which are very common [22]. However, the frequent involvement of psychotropic medication in adverse drug events of older people with dementia [2], the anticholinergic interaction with anti-dementia drugs [23], and other adverse outcomes related to anticholinergic medication in people with dementia [5], signal that further research is needed into this prescribing, and particularly how to meet mental health needs without increasing AEC [24, 25].

A proportion of our cohort had been exposed to the intervention in SLaM memory services that systematically rated the AEC of the medication list and communicated results to the GP, with the intention to trigger review that would stop inappropriate AEC medication. We analysed whether patients exposed to the intervention benefitted from reduced AEC scores, comparing with patients who were seen in the memory clinic earlier than the intervention roll-out, and those who were diagnosed at a similar time with dementia but never attended the SLaM memory services. There have been other initiatives in SLaM and the wider healthcare community to reduce anticholinergic prescribing, but the DiD design looking at the *change* in AEC at the point of diagnosis/intervention against control groups decreases the influence of such confounding. All results showed no significant difference except in the “high AEC” subgroup comparison of the intervention and external control group, where the ATT was positive (+0.758, +0.02 to +1.50), which favours the external group. These results suggest that patients who were exposed to the AEC documentation intervention did not show any significant benefit in their overall AEC score six months after diagnosis compared to if they had not been exposed.

There are a number of considerations when evaluating these results. There were differences between the groups, and this was more marked in the external group. Although the sensitivity analysis shows that adding in the measured differences between the group did not change the ATT estimate, the external individuals likely had characteristics that had meant they were not seen in memory clinic, such as being in hospital when diagnosed, meaning unmeasured confounding might be present such as the availability of a medication review in hospital. Therefore, the comparison that better meets the assumptions is with the early group. We also note that the AEC documentation intervention period (2019-2024) overlapped the significant disruption from COVID-19 and other primary care pressures [26], which may have reduced the likelihood that the work of deprescribing could be followed through. Average change in the overall AEC score was also seen to be masking significant changes on the individual level and change in the prescribing of specific medications. This means that the intervention may have had an impact on prescribing that the ATT could not reflect. Indeed many deprescribing interventions for older people with dementia show no or small objective effects due to the complexity [27].

Next steps for the AEC documentation intervention are to collaborate with colleagues in primary care to design systems that will benefit people being diagnosed with dementia going forward. Amitriptyline prescriptions merit further investigation for this or similar datasets, given that it makes up 21% or pre-diagnosis AEC burden and 14% afterwards, but it is usually prescribed at comparatively low doses. We intend to carry out propensity score difference in difference analysis for this data, to see whether the differences in the populations account the lack of effect found, and we will study those patients who decreased AEC, to look for insights that can be generalised.

### Strengths and weaknesses

Links between academic institutions and clinical centres can lead innovation and rapid implementation, for example, of the AEC scale. Evaluations such as this study to see whether an intervention is performing as expected are a necessary part of a learning healthcare system [28]. This was assisted by a near unique dataset that combines dementia factors from secondary care with primary care data for variables such as prescribing. This necessarily limited the cohort to the London Borough of Lambeth. Although Lambeth is very diverse, the population and GPs may not reflect other areas of London, England or elsewhere. However, the issues involved will translate widely: communication between services, the risk and benefits in prescribing for dementia, and rising mental health need.

A weakness is that we imputed likely intervention status through years and services accessed, rather than being able to use the intervention itself, which could have caused misclassification. We assumed that all prescription changes in response to advice would be made by six months after FDD dementia, and the definition of any prescription in six months as positive probably over-estimates the overall AEC score, especially intermittent or were tapering medication. The DiD model used makes a number of assumptions, which may be strained by the real-life complexity, such as different trends for deprescribing of different medications. More complex models could have addressed some, but not all, of the issues identified, and we will update with a modified analysis.

## Conclusion

Optimising medication for older adults and especially for those also living with dementia is challenging. The AEC documentation intervention was introduced to ensure that GPs were aware of the medications that may be having an anticholinergic effect on cognition, as an essential prerequisite to consideration for deprescribing in people with vulnerable cognition. Although this study did not find a beneficial causal effect of this intervention on overall anticholinergic change, there were positive changes in prescribing for people with dementia, such as reductions in physical health medications with high scores after diagnosis. However, the continuation and commencement of psychotropics could be setting many patients up for more adverse cognitive effects. The results suggest that more engagement with primary care may be beneficial for research and service improvement going forward.

## Research data transparency and availability

The data used in this study are available at CRIS at South London and Maudsley BRC hub, but restrictions apply for data confidentiality, see https://www.maudsleybrc.nihr.ac.uk/facilities/clinical-record-interactive-search-cris/information-for-researchers/

The authors have completed a RECORD / STROBE checklist, available as Appendix 3

## Data Availability

https://doi.org/10.13140/RG.2.2.14629.42729

---

**Supplementary Figure 1.**
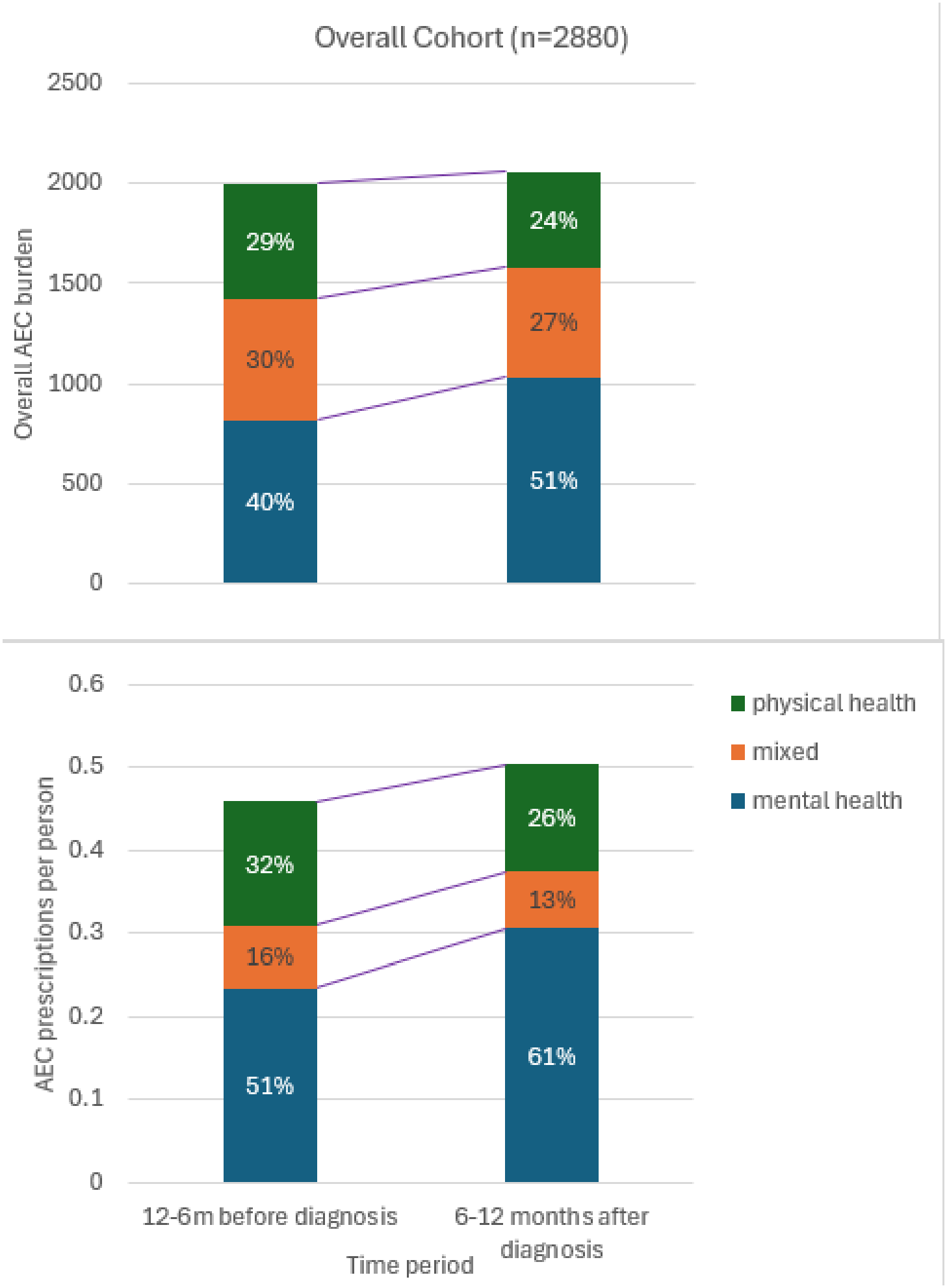
Prescribed medication with AEC score, broken down to probable mental health, physical health and mixed use for people with dementia around the time of diagnosis. Left pane shows the whole cohort. Bottom charts show number of medicines prescribed per person. Top chart shows AEC burden. Percentages are proportion of the bar.

## Supplementary Material

**Supplementary Table 1.** Variables used in analysis, with index being the first documented dementia diagnosis date

| **Variable** | **Source** | **Timing** | **Detail** |
|---|---|---|---|
| Basic |  |  |  |
| Sex | LDN | NA | Female / Male |
| Age (at diagnosis) | derived | index | From year of birth from LDN (approximate as year of birth, not date of birth given) |
| Dementia |  |  |  |
| Subtype of dementia | CRIS/LDN | see detail | Taking CRIS most recent diagnosis if present, and LDN most often recorded subtype if no CRIS diagnosis: AD / Vascular or mixed AD and vascular dementia / Other / Unspecified |
| Dementia severity | CRIS | closest to index (within 6 months) | Severity from MMSE if there was a valid MMSE in the six month window (**valid** = has denominator >26 **and** is not 0). If no valid MMSE in window, use HONOS cognitive score if this is in six month window.<br>MMSE was used in 2196 cases, HoNOS was used in 800 cases, neither was available in 62 cases.<br>- mild=MMSE>22 or HONOS=0-2<br>- mod=MMSE 18-22 or HONOS=3<br>- severe=MMSE<18 or HONOS=4<br>- unknown=no MMSE or HONOS in window |
| Activities of daily living problems | CRIS | closest to index | Including moderate or severe problem (score 3 or 4) |
| Health |  |  |  |
| Comorbidity score | LDN | up until index | This was a modified Charlson comorbidity score [1] (reference 12 in main paper). Using Read codes (which are given alongside SNOMED and EMIS codes) from established lists for up to 15 conditions (dementia not counted), and original weighting. The code lists used to define each comorbidity were derived from the Caliber project (accessible at https://phenotypes.healthdatagateway.org/). A spreadsheet of our codes available at DOI: 10.13140/RG.2.2.14629.42729, with definitions of the items and weights.<br>Possible score: 0-30<br>Actual scores: 0-13 (median 2, IQR 0-3) |
| History of falls | LDN | up until index | From Caliber Read code list |
| GP contact | LDN | two years before index | A count for face-to-face and phone/virtual consultations, split into above and below median |
| Medication |  |  |  |
| AEC medication | LDN | In specified six-month intervals | Medications scoring 1, 2 or 3 on the Anticholinergic Effect on Cognition scale, see table x |
| Overall AEC | derived | In specified six-month intervals | The combined AEC score from all AEC medication prescribed in the period |
| High AEC | derived | In specified six-month intervals | With overall AEC 3 or more or any single medication scoring AEC 2 or more |

*AD = Alzheimer’s disease; AEC = Anticholinergic effect on cognition; CRIS = Clinical Research Information Search (at South London and Maudsley); HoNOS = Health of the Nation Outcome Scales (65+); LDN = Lambeth DataNet; MMSE = Mini-Mental State Examination*
[1] Charlson ME, Pompei P, Ales KL, MacKenzie CR. A new method of classifying prognostic comorbidity in longitudinal studies: development and validation. *Journal of chronic diseases* 1987; **40**(5): 373-83.

**Supplementary Table 2.**
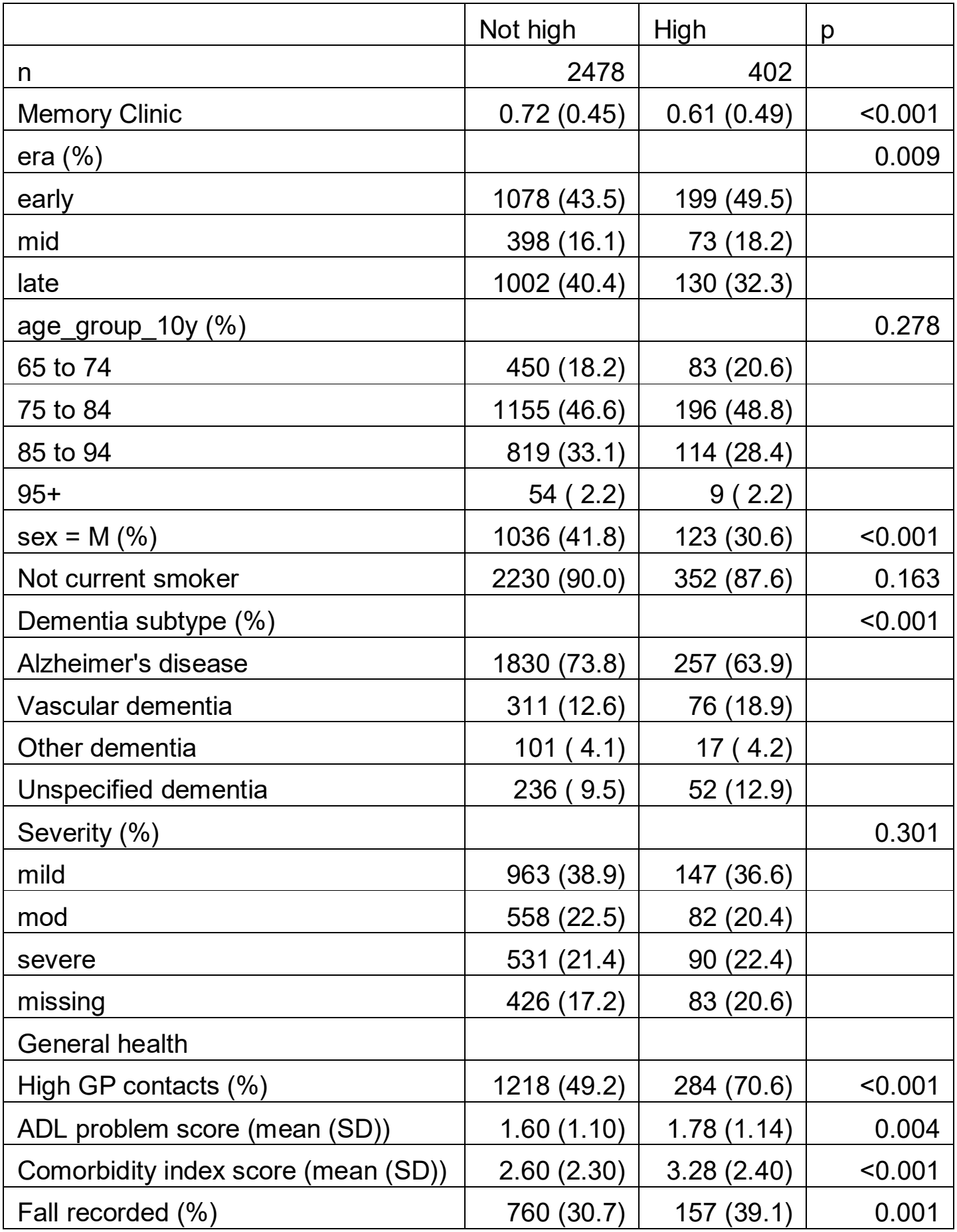
A comparison of those with high AEC at baseline (before) in the complete cohort. High AEC is defined as having overall AEC 3+ or individual medication AEC 2+, and would have received advice had they been in the AEC documentation group.

**Supplementary Table 3.**
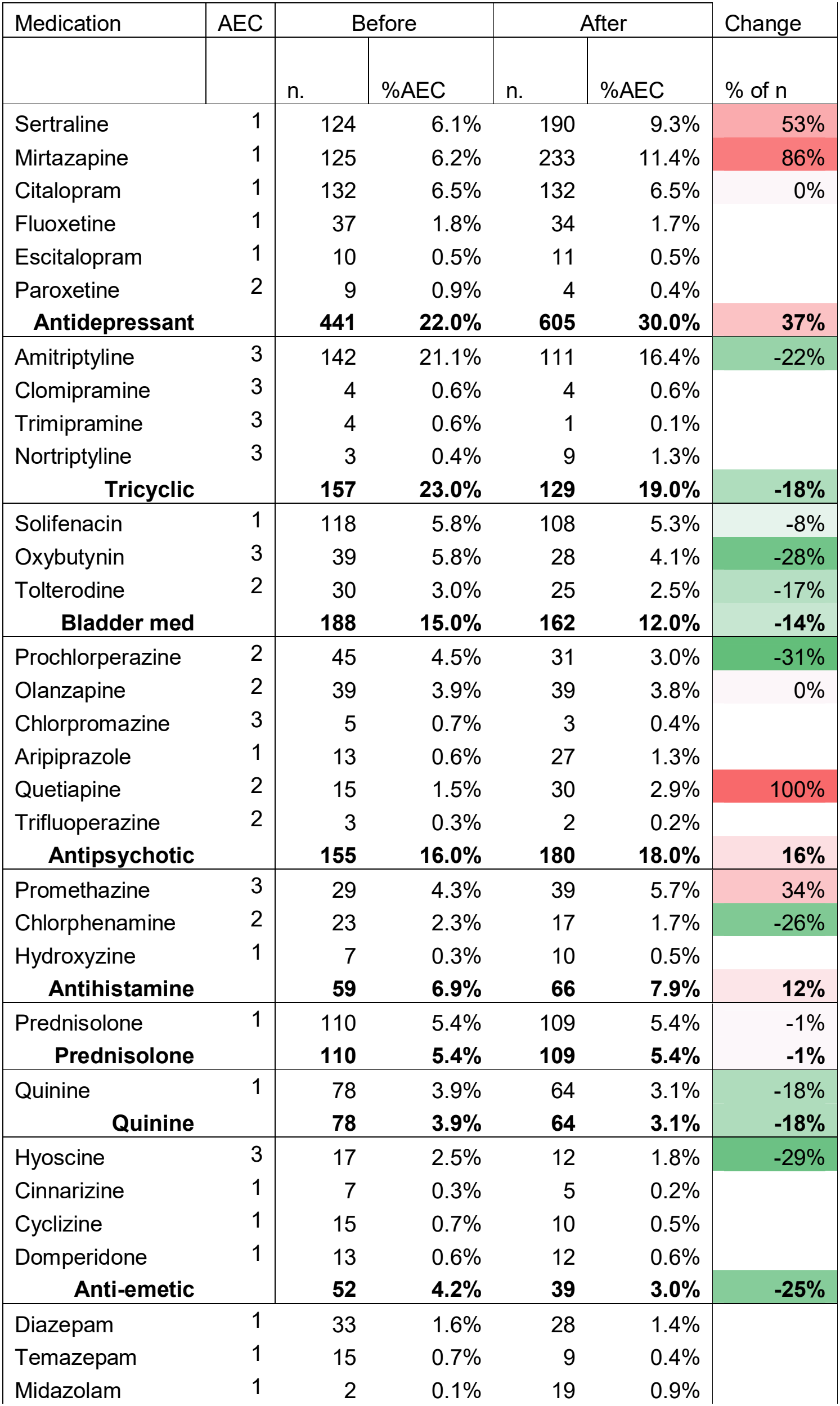
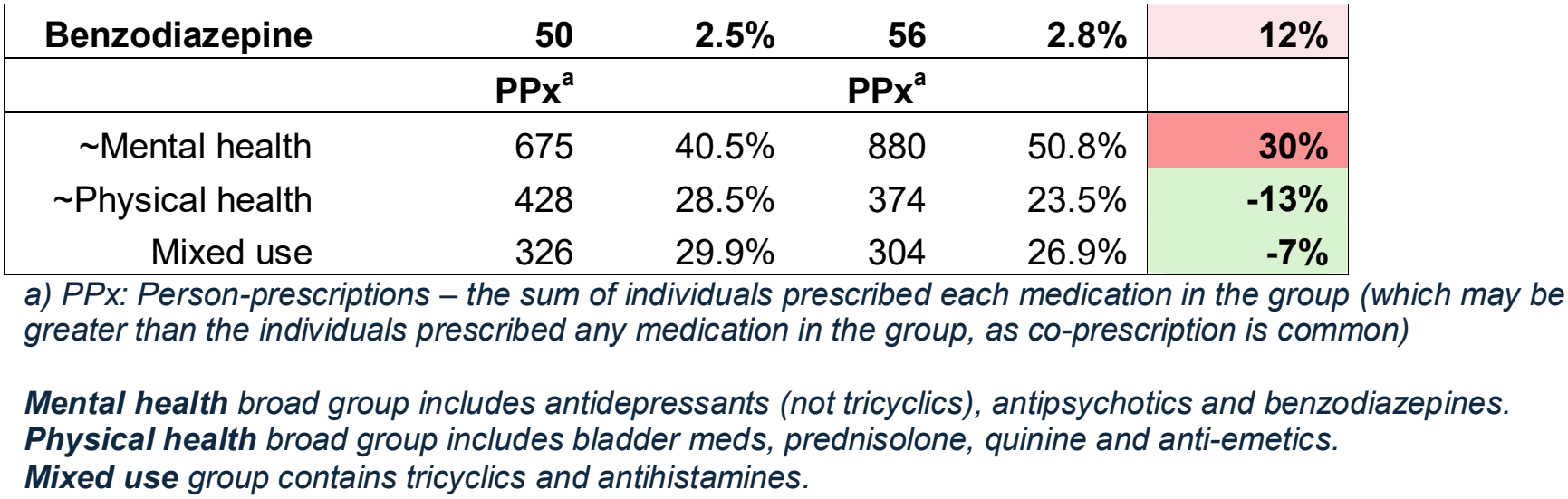
Anticholinergic Effect on Cognition (AEC) medication prescribed before and after diagnosis by subgroup (represented underneath medications in bold), including change in numbers of people prescribed for those medications accounting for 5% or more of the total AEC load. AEC documentation group and whole cohort (including the AEC documentation group). Shading reflects person change.

**Supplementary Table 2.** Comparison of the three groups with only patients with high AEC at baseline.

|  | Control: external | Control: early | Intervention: AEC doc | intervention vs external |  | intervention vs early |  |
| n | 51 | 117 | 79 | SMD | p-value | SMD | p-value |
|---|---|---|---|---|---|---|---|
| **Age group (%)** |  |  |  |  | 0.527 |  | 0.343 |
| 65 to 74 | 16 ( 31.4) | 18 (15.4) | 19 ( 24.1) | 0.164 |  | 0.220 |  |
| 75 to 84 | 19 ( 37.3) | 64 (54.7) | 37 ( 46.8) | 0.193 |  | 0.159 |  |
| 85+ | 16 ( 31.4) | 35 (29.9) | 23 ( 29.1) | 0.050 |  | 0.018 |  |
| **Sex (%)** |  |  |  |  | 0.995 |  | 0.811 |
| Male (%) | 14 ( 27.5) | 31 (26.5) | 23 ( 29.1) | 0.036 |  | 0.058 |  |
| **Smoking (%)** |  |  |  |  | **0.005** |  | 0.614 |
| Not current smoker | 38 ( 74.5) | 106 (90.6) | 74 ( 93.7) | 0.544 |  | 0.115 |  |
| **Dementia subtype (%)** |  |  |  |  | **<0.001** |  | 0.142 |
| Alzheimer's disease | 25 ( 49.0) | 85 (72.6) | 67 ( 84.8) | 0.823 |  | 0.301 |  |
| **Severity (%)** |  |  |  |  | **0.004** |  | 0.949 |
| mild | 11 ( 21.6) | 52 (44.4) | 38 ( 48.1) | 0.579 |  | 0.074 |  |
| mod | 10 ( 19.6) | 25 (21.4) | 16 ( 20.3) | 0.018 |  | 0.027 |  |
| severe | 11 ( 21.6) | 24 (20.5) | 14 ( 17.7) | 0.098 |  | 0.071 |  |
| missing | 19 ( 37.3) | 16 (13.7) | 11 ( 13.9) | 0.557 |  | 0.006 |  |
| **General health** |  |  |  |  |  |  |  |
| High GP contacts (%) | 42 ( 82.4) | 85 (72.6) | 52 ( 65.8) | 0.386 | 0.063 | 0.148 | 0.388 |
| ADL problem score (mean (SD)) | 1.84 (1.33) | 1.66 (1.05) | 1.64 (1.15) | 0.161 | 0.389 | 0.018 | 0.889 |
| Comorbidity index score (mean (SD)) | 3.29 (2.52) | 3.50 (2.38) | 3.32 (2.42) | 0.085 | 0.960 | 0.075 | 0.608 |
| Fall recorded (%) | 27 ( 52.9) | 40 (34.2) | 34 ( 43.0) | 0.199 | 0.355 | 0.182 | 0.270 |

Dementia subtypes other than Alzheimer’s and age above 85 collapsed to maintain minimum cell sizes.
SMD = standardised mean difference.
Red text = imbalance (>0.1). Red shading = severe imbalance (>0.2)

Full regression model results, highlighting the difference in difference coefficients

### A. AEC documentation (era late) vs early for high AEC

**Supplementary Table 3.** Linear regression of overall AEC score with robust standard errors for era (intervention = late, early = early) for patients with high initial AEC (n=196), without patient characteristics

|  | Estimate | SE | t | p | coefficient | 95% confidence interval |
|---|---|---|---|---|---|---|
| (Intercept) | 3.4274 | 0.1221 | 28.0683 | <0.0001 | 3.43 | (3.19 to 3.67) |
| era=late (v early) | -0.0982 | 0.1768 | -0.5557 | 0.5788 | -0.10 | (-0.45 to 0.25) |
| time=after (v before diagnosis) | -1.3761 | 0.1639 | -8.396 | <0.0001 | -1.38 | (-1.7 to -1.05) |
| interaction (era:time) | -0.0037 | 0.2665 | -0.0138 | 0.989 | -0.004 | (-0.53 to 0.52) |

**Supplementary Table 4.** Linear regression of overall AEC score with robust standard errors for era (intervention = late, early = early) for patients with high initial AEC (n=196), with patient characteristics

|  | Coefficient | 95% confidence interval | p-value |
|---|---|---|---|
| (Intercept) | 3.39 | (3.12 to 3.66) | <0.0001 |
| era = late | -0.05 | (-0.42 to 0.31) | 0.7712 |
| time = after | -1.38 | (-1.7 to -1.05) | **<0.0001** |
| sex Male | -0.23 | (-0.7 to 0.24) | 0.3395 |
| vascular subtype | 0.31 | (-0.24 to 0.87) | 0.2673 |
| other subtype | 0.28 | (-0.62 to 1.18) | 0.54 |
| unspecified subtype | 0.97 | (-1.68 to 3.62) | 0.4727 |
| era:time | -0.004 | (-0.53 to 0.52) | 0.989 |

### B. AEC documentation (memory clinic) vs external

**Supplementary Table 5.**
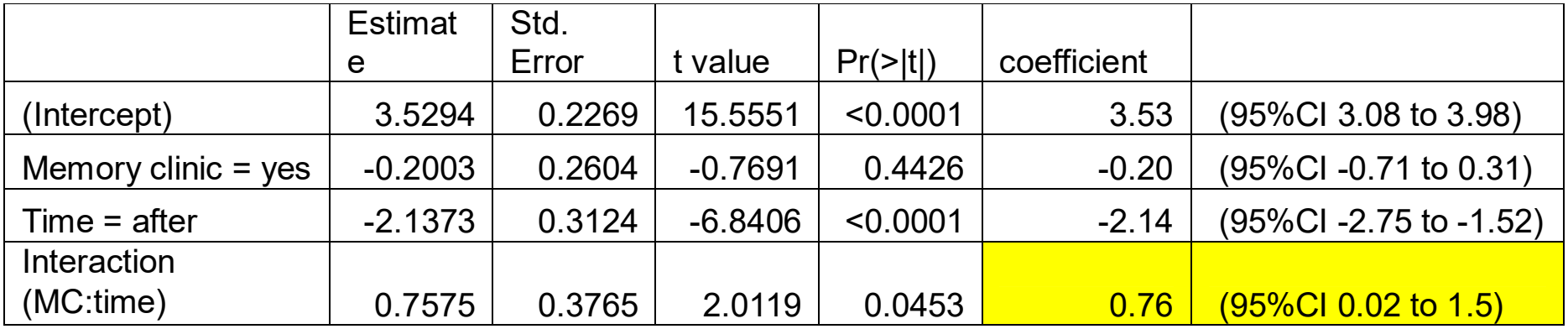
Linear regression of overall AEC score with robust standard errors for memory clinic (intervention = yes, external = no) for patients with high initial AEC (n=130), without patient characteristics

**Supplementary Table 6.** Linear regression of overall AEC score with robust standard errors for memory clinic (intervention = yes, external = no) for patients with high initial AEC (n=130), with patient characteristics

|  | cofficient | 95% CI | Pr(>\|t\|) |
|---|---|---|---|
| (Intercept) | 3.29 | (95%CI 2 to 4.58) | <0.0001 |
| memory clinic = true | -0.12 | (95%CI -0.64 to 0.41) | 0.6596 |
| time = after | -2.14 | (95%CI -2.75 to -1.52) | <0.0001 |
| sexM | -0.15 | (95%CI -0.64 to 0.34) | 0.5544 |
| Non-smoker | 0.24 | (95%CI -0.67 to 1.15) | 0.6079 |
| Vascular dementia (vs AD) | -0.16 | (95%CI -0.91 to 0.58) | 0.6626 |
| Other spec dementias (vs AD) | 0.72 | (95%CI -0.21 to 1.65) | 0.1268 |
| Unspecified dementia (vs AD) | 0.59 | (95%CI -0.11 to 1.28) | 0.0994 |
| Mod dementia (v mild severity) | 0.48 | (95%CI -0.16 to 1.11) | 0.1422 |
| Severe dementia (vs mild severity) | 0.30 | (95%CI -0.33 to 0.93) | 0.3505 |
| Unknown severity (vs mild severity) | 0.20 | (95%CI -0.31 to 0.71) | 0.4471 |
| GP use above median | -0.35 | (95%CI -0.88 to 0.19) | 0.2027 |
| memory clinic:time | 0.76 | (95%CI 0.02 to 1.5) | 0.0453 |

### B. AEC documentation (memory clinic) vs external

**Supplementary Table 7.** Linear regression of overall AEC score with robust standard errors for era (intervention = late, early = early) for all patients (n=1671), without patient characteristics

|  | Estimate | SE | t-value | Pr(>\|t\|) | Coefficient (95% CI) |
|---|---|---|---|---|---|
| (Intercept) | 0.6694 | 0.0442 | 15.1563 | <0.001 | 0.67 (0.58 to 0.76) |
| era=late (vs early) | -0.131 | 0.058 | -2.2575 | 0.024 | -0.13 (-0.24 to -0.02) |
| time=after (vs before diagnosis) | -0.0188 | 0.0404 | -0.4661 | 0.6412 | -0.02 ( -0.10 to 0.06) |
| interaction (era:time) | 0.0615 | 0.0553 | 1.1118 | 0.2663 | 0.06 ( -0.05 to 0.17) |

**Supplementary Table 8.** Linear regression of overall AEC score with robust standard errors for era (intervention = late, early = early) for all patients (n=1671), with patient characteristics

|  | cofficient (95% CI) | Pr(>\|t\|) |
|---|---|---|
| (Intercept) | 0.55 (95%CI 0.35 to 0.74) | <0.001 |
| era=late (v early) | -0.13 (95%CI -0.23 to -0.02) | **0.0174** |
| time=after (v before diagnosis) | 0.01 (95%CI -0.06 to 0.08) | 0.811 |
| Age 75-84 (vs 65-74 | -0.12 (95%CI -0.24 to 0.01) | 0.0608 |
| Age 85-94 (vs 65-74) | -0.26 (95%CI -0.39 to -0.13) | 0.0001 |
| Age 95+(vs 65-74) | -0.18 (95%CI -0.51 to 0.14) | 0.268 |
| sexM | -0.28 (95%CI -0.37 to -0.19) | **<0.001** |
| Non-smoker | -0.07 (95%CI -0.22 to 0.08) | 0.3733 |
| Vascular dementia (vs AD) | 0.16 (95%CI 0.03 to 0.29) | **0.0191** |
| Other spec dementias (vs AD) | 0.28 (95%CI 0.03 to 0.52) | **0.0274** |
| Unspecified dementia (vs AD) | 0.32 (95%CI 0.13 to 0.5) | **0.0008** |
| Mod dementia (v mild severity) | -0.03 (95%CI -0.14 to 0.08) | 0.539 |
| Severe dementia (vs mild severity) | 0.11 (95%CI -0.01 to 0.24) | 0.0771 |
| Unknown severity (vs mild severity) | 0.06 (95%CI -0.06 to 0.18) | 0.3379 |
| GP use above median | 0.4 (95%CI 0.31 to 0.49) | **<0.001** |
| ADL difficulties | 0.06 (95%CI 0.02 to 0.1) | **0.0031** |
| Comorbidity score (per point) | 0.04 (95%CI 0.02 to 0.06) | **0.0001** |
| Previous falls | 0.1 (95%CI 0 to 0.21) | **0.0405** |
| interaction (era:time) | -0.002 (95%CI -0.1 to 0.1) | 0.9759 |

Note: bold indicates statistical significance for association with AEC score

### D. AEC documentation versus external for all

**Supplementary Table 9.**
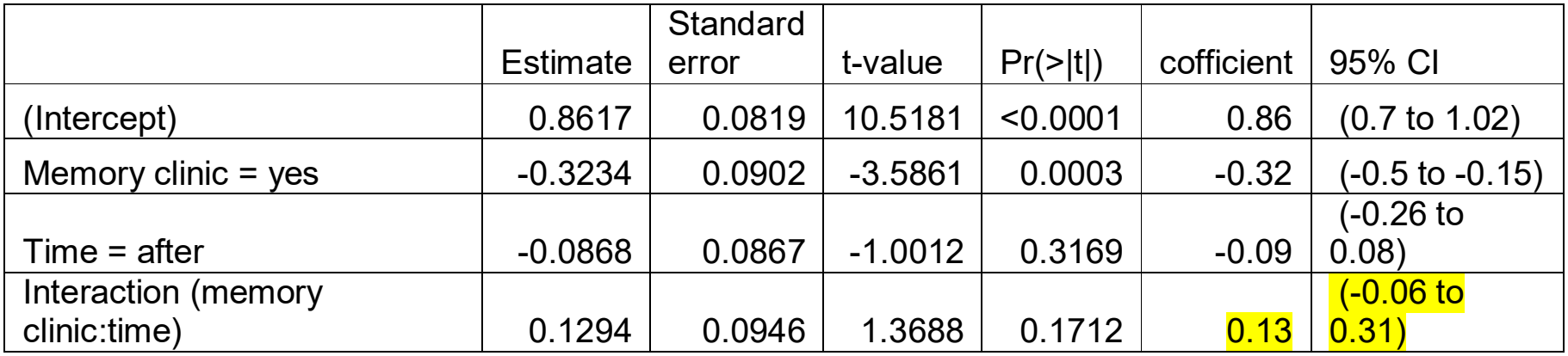
Linear regression of overall AEC score with robust standard errors for memory clinic (AEC documentation = yes, external = no) for all patients (n=1132) without patient characteristics

|  | Estimate | Standard error | t-value | Pr(>\|t\|) | cofficient | 95% CI |
|---|---|---|---|---|---|---|
| (Intercept) | 0.8617 | 0.0819 | 10.5181 | <0.0001 | 0.86 | (0.7 to 1.02) |
| Memory clinic = yes | -0.3234 | 0.0902 | -3.5861 | 0.0003 | -0.32 | (-0.5 to -0.15) |
| Time = after | -0.0868 | 0.0867 | -1.0012 | 0.3169 | -0.09 | (-0.26 to 0.08) |
| Interaction (memory clinic:time) | 0.1294 | 0.0946 | 1.3688 | 0.1712 | 0.13 | (-0.06 to 0.31) |

**Supplementary Table 10.** Linear regression of overall AEC score with robust standard errors for memory clinic (AEC documentation = yes, external = no) for all patients (n=1132), with patient characteristics

|  | cofficient | 95% CI | Pr(>\|t\|) |
|---|---|---|---|
| (Intercept) | 0.71 | (0.44 to 0.97) | <0.0001 |
| memory clinic = yes | -0.19 | (-0.35 to -0.04) | **0.0124** |
| time = after | 0.03 | (-0.09 to 0.15) | 0.7381 |
| age 75 to 84 | -0.08 | (-0.23 to 0.06) | 0.1712 |
| age 85 to 94 | -0.20 | (-0.36 to -0.03) | **0.0040** |
| age 95+ | -0.25 | (-0.66 to 0.17) | 0.1468 |
| sex Male | -0.22 | (-0.33 to -0.11) | **<0.0001** |
| smoking not current | -0.09 | (-0.25 to 0.08) | 0.2229 |
| vascular subtype | 0.19 | (0.02 to 0.36) | **0.0053** |
| other subtype | 0.20 | (-0.1 to 0.49) | 0.1002 |
| unsp subtype | 0.24 | (0.01 to 0.47) | **0.0078** |
| moderate severity | -0.08 | (-0.21 to 0.05) | 0.1352 |
| severe severity | 0.06 | (-0.09 to 0.21) | 0.3292 |
| unknown severity | 0.02 | (-0.14 to 0.17) | 0.7992 |
| GP use high | 0.46 | (0.35 to 0.57) | **<0.0001** |
| activities of daily living difficulties | 0.02 | (-0.03 to 0.07) | 0.3901 |
| comorbidity score | 0.04 | (0.01 to 0.07) | **0.0002** |
| hx of falls | 0.08 | (-0.04 to 0.21) | 0.1044 |
| memory clinic:time | -0.03 | (-0.17 to 0.1) | 0.7375 |

Note: bold indicates statistical significance for association with AEC score

## Appendix 1: Dementia search terms and algorithm

**Dementia** assigned if:

- One ICD code
- or one High specificity Read code
- or two different Low specificity Read code

from the lists below

**ICD**-10 from CRIS: F00-03

**Read** codes from LDN (Read codes available in LDN for all years) from *SAIL Dementia e-Cohort*

| Description | Read code | **"High" or "Low" specificity** |
|---|---|---|
| [X] Dementia in Alzheimer's disease | Eu00. | High |
| [X]Dementia in Alzheimer's disease with early onset | Eu000 | High |
| [X]Dementia in Alzheimer's disease with late onset | Eu001 | High |
| [X]Dementia in Alzheimer's disease, atypical or mixed type | Eu002 | High |
| [X]Dementia in Alzheimer's disease, unspecified | Eu00z | High |
| Alzheimer’s disease | F110. | High |
| Alzheimer’s disease with early onset | F1100 | Low |
| Alzheimer’s disease with late onset | F1101 | High |
| Senile degeneration of brain | F112. | Low |
| [X] Other Alzheimer's disease | Fyu30 | High |
| Multi-infarct dementia | E004. | High |
| Uncomplicated arteriosclerotic dementia | E0040 | High |
| Arteriosclerotic dementia with delirium | E0041 | High |
| Arteriosclerotic dementia with paranoia | E0042 | High |
| Arteriosclerotic dementia with depression | E0043 | High |
| Arteriosclerotic dementia NOS | E004z | High |
| [X]Vascular dementia | Eu01. | High |
| [X]Vascular dementia of acute onset | Eu010 | High |
| [X]Multi-infarct dementia | Eu011 | High |
| [X]Other vascular dementia | Eu01y | High |
| [X]Vascular dementia, unspecified | Eu01z | High |
| Cerebral degeneration due to cerebrovascular disease | F11x2 | Low |
| Binswanger's disease | F21y2 | High |
| [X] Lewy body dementia | Eu025 | High |
| Lewy body disease | F116. | High |
| [X] Dementia in Picks disease | Eu020 | High |
| Pick's disease | F111. | High |
| Frontotemporal degeneration | F118. | Low |
| Jakob-Creutzfeldt disease | A411. | Low |
| Sporadic Creutzfeldt-Jakob disease | A4110 | Low |
| Alcoholic dementia, NOS | E012. | Low |
| Dementia in conditions EC | E041. | High |
| [X] Dementia in other diseases classified elsewhere | Eu02. | High |
| [X] Dementia in Creutzfeldt-Jacob disease | Eu021 | High |
| [X] Dementia in Huntington’s disease | Eu022 | High |
| [X] Dementia in Parkinson’s disease | Eu023 | High |
| [X] Dementia in HIV disease | Eu024 | High |
| [X]Dementia in other specified diseases classified elsewhere | Eu02y | High |
| [X]Mental and behavioural disorders due to use of alcohol: amnesic syndrome | Eu106 | Low |
| [X]Mental and behavioural disorders due to use of alcohol: residual and late-onset psychotic disorder | Eu107 | Low |
| Cerebral degeneration due to Jacob-Creutzfeldt disease | F11x7 | Low |
| Cerebral degeneration due to Parkinson’s disease | F11x9 | Low |
| Corticobasal degeneration | F11y2 | Low |
| H/O: dementia | 1461 | High |
| Assessment of psychotic and behavioural symptoms of dementia | 38C13 | Low |
| GDS level 4 - moderate cognitive decline | 3AE3. | High |
| GDS level 5 - moderately severe cognitive decline | 3AE4. | High |
| GDS level 6 - severe cognitive decline | 3AE5. | High |
| GDS level 7 - very severe cognitive decline | 3AE6. | High |
| Dementia monitoring | 66h.. | High |
| Dementia annual review | 6AB.. | Low |
| Dementia medication review | 8BM02 | Low |
| Shared care – prescribing drug for dementia | 8BM50 | High |
| Shared care – prescribing drug for dementia declined | 8BM60 | High |
| Antipsyc drug therapy dementia | 8BPa. | High |
| Dementia advance care plan | 8CMe0 | Low |
| Review of dementia advance care plan | 8CMG2 | Low |
| Dementia care plan | 8CMZ. | Low |
| Dementia care plan agreed | 8CMZ0 | Low |
| Dementia care plan reviewed | 8CMZ1 | Low |
| Dementia care plan declined | 8CMZ2 | Low |
| Dementia care plan review declined | 8CMZ3 | Low |
| Dementia advance care plan agreed | 8CSA. | Low |
| Referral to dementia care advisor | 8Hla. | Low |
| Dementia adv care plan declnd | 8IAe0 | Low |
| Dementia advance care plan review declined | 8IAe2 | Low |
| Exception reporting: dementia quality indicators | 9hD.. | Low |
| Excepted from dementia quality indicators: patient unsuitable | 9hD0. | Low |
| Excepted from dementia quality indicators: informed dissent | 9hD1. | Low |
| Dementia monitoring administration | 9Ou.. | Low |
| Dementia monitoring first letter | 9Ou1. | Low |
| Dementia monitoring second letter | 9Ou2. | Low |
| Dementia monitoring third letter | 9Ou3. | Low |
| Dementia monitoring verbal invite | 9Ou4. | Low |
| Dementia monitoring telephone invite | 9Ou5. | Low |
| Senile and presenile organic psychotic condition | E00.. | Low |
| Uncomplicated senile dementia | E000. | High |
| Pre-senile dementia | E001. | Low |
| Uncomplicated pre-senile dementia | E0010 | Low |
| Pre-senile dementia with delirium | E0011 | Low |
| Pre-senile dementia with paranoia | E0012 | Low |
| Pre-senile dementia with depression | E0013 | Low |
| Pre-senile dementia NOS | E001z | Low |
| Senile dementia with depressive or paranoid features | E002. | High |
| Senile dementia with paranoia | E0020 | High |
| Senile dementia with depression | E0021 | High |
| Senile dementia with depressive or paranoid features NOS | E002z | High |
| Senile dementia with delirium | E003. | Low |
| Drug induced dementia | E02y1 | Low |
| [X]Sub-cortical vascular dementia | Eu012 | High |
| [X]Mixed cortical and sub-cortical vascular dementia | Eu013 | High |
| [X] Unspecified dementia | Eu02z | High |
| [X] Delirium superimposed on dementia | Eu041 | Low |

## Appendix 2: Designing the Causal Analysis

Figure A1.1 shows a directed acyclic graph of our causal model. The AEC documentation intervention (marked ‘medichec’ after the tool used to do the calculation) was our exposure. The exposure was determined by whether a patient was seen in memory clinic and the year. Whether they were seen in memory clinic was due to the clinical features that we have measured, and various potential unmeasured factors. Clinical features include dementia (subtype, severity, etc.) and physical health (comorbidities, frailty, etc.). If the outcome is AEC prescribing at a particular point (A1.1a), this was also influenced by clinical features and the era, as prescribing trends change. The DAG identified two potential confounding paths, through clinical features and the year, meaning that AEC may have varied systematically between exposure groups for reasons other than the intervention. However, whereas the action of AEC documentation is at a defined time in the patient journey there is no reason to believe that clinical features or year acted specifically at that point. Figure A1.1b shows that we have considered the change in AEC before and after the intervention (and the equivalent period in the controls), and assumed that clinical features and era had their effect on absolute AEC, rather than the change at this point. This removed the confounding paths from the evaluation of the effect of the intervention.

**Figure A1.1.**
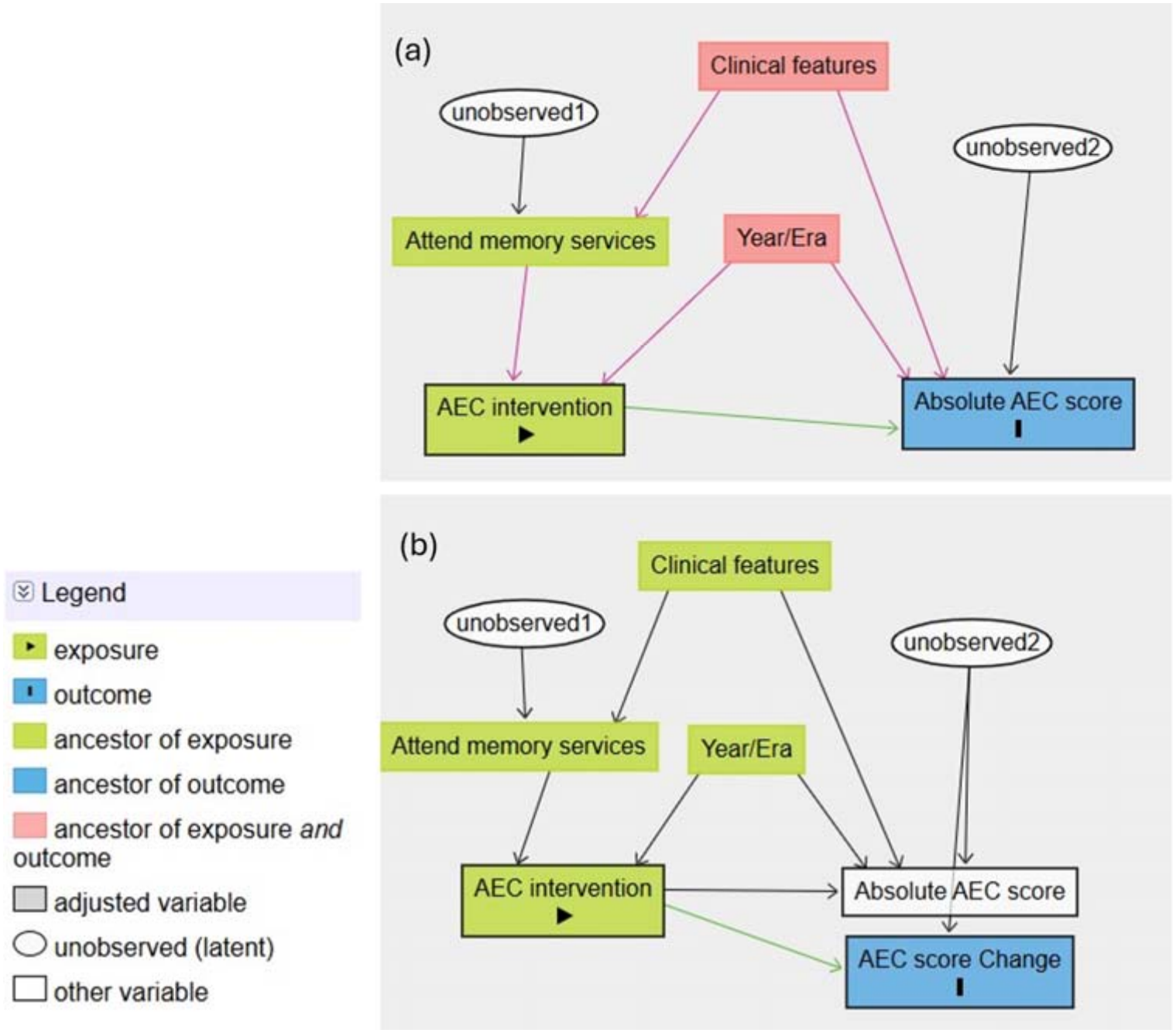
Directed Acyclic Graph showing the expected relationships between receiving AEC documentation and AEC score from prescribed medication

Assumptions for a difference in difference approach are consistency, positivity, parallel trends and stable unit treatment value assumption (SUTVA) as outlined in **Error! Reference source** not found.. The consistency assumption required that the outcome we observed for someone exposed to the AEC documentation intervention was the same as the potential outcome under exposure in the causal model, and that the observed outcome for an unexposed individual equalled their potential outcome under non-exposure. The positivity assumption requires that everyone in the group would have been eligible for the intervention, and the controls would have been eligible if they had gone to the memory clinic after 2018, given they were newly documented with dementia. However, the external group may have had clinical features that would have prevented them being referred to memory clinic (e.g. being an inpatient in hospital), which could have limited positivity, or it could be argued that being in hospital was more an unmeasured confounder, which would limit ignorability instead. If the assumption that clinical features affect baseline AEC but not change over the diagnostic period is incorrect, then differences between the intervention group and the external group may lead to violating this. We will include a sensitivity analysis to see if inclusion of any imbalance changes the ATT, but a propensity score difference-in-difference design would be more robust. Parallel trends assumed that, other than due to the intervention, all other changes in AEC within the groups, were likely to be mirrored in all the groups. We assessed this by plotting the AEC scores of each group and subgroup in 6 month groups from 2 years prior to 2 years post diagnosis (care needs to be taken with data after 1 year due to bias from selective mortality), This sees no gross deviation, although the external curves conform less to the intervention group curves. SUTVA can be split into non-interference and stable treatment. The AEC documentation intervention roll-out selectively affected the exposed, and was not thought to violate non-interference. There may have been smaller effects of the intervention on AEC awareness, but this was unlikely to affect the change in AEC in the way measured for outcome. Stable treatment assumed that the intervention was the same for all, which it was, however the implementation of the AEC documentation intervention was different from those with high and low AEC, as only the former received advice. Therefore the effect of the intervention on people with high AEC was likely to meet this assumption better.

**Table 4.** Causal assumptions relevant to this analysis

| Assumption | Rule | Relevance |
|---|---|---|
| Consistency | The outcomes we actually observe for someone who is exposed or non-exposed matches the potential outcome associated with that exposure status. | The exposure was deterministically defined by the AEC documentation intervention rollout and eligibility, and prescribing measured identically for all, so reasonable to assume consistency. |
| Positivity | All individuals in the data would have been eligible for the intervention | All included people were at the point of dementia diagnosis, which is the patient-group that this intervention was designed for. |
| Ignorability | No unmeasured confounding | We identified the main sources of confounding, but cannot rule out unmeasured confounding. |
| Non-interference | The receipt of intervention to one person or group does not affect other people | Receipt of ‘AEC documentation’ did not immediately impact others. |
| Stable treatment | Everyone in the exposed group should receive the same treatment | The AEC documentation intervention was the same for all exposed, although it resulted in advice to GP only in those with high AEC. |
| Parallel Trends | The groups have the same trends over time, except for fluctuations caused by the intervention | Groups were likely to have different absolute levels of AEC score due to clinical features, but all other influences were likely to be the same between groups |

**Figure A1.2.**
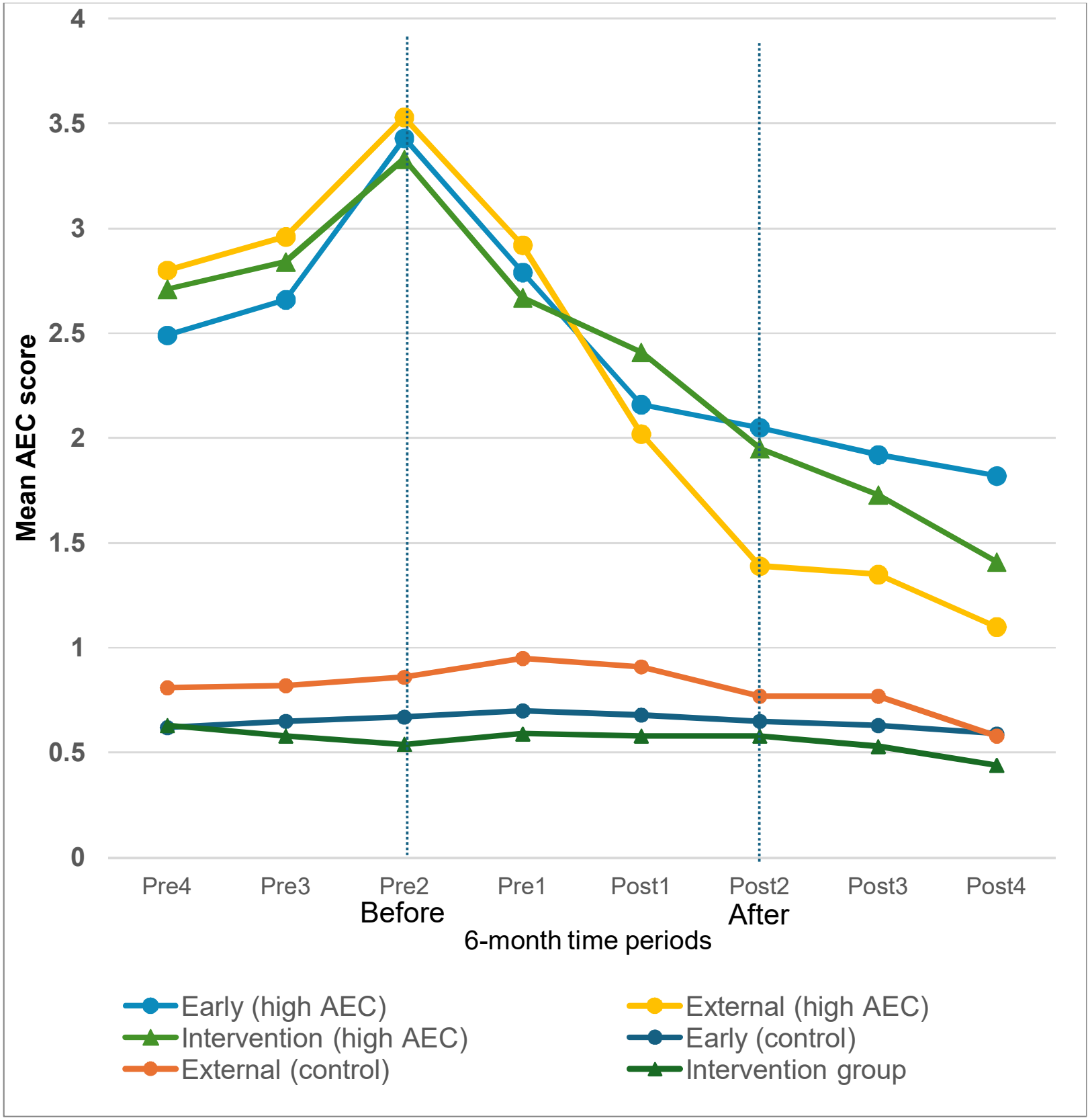
Directed Acyclic Graph showing the expected relationships between receiving AEC documentation and AEC score from prescribed medication

**The RECORD statement - checklist of items, extended from the STROBE statement, that should be reported in observational studies using routinely collected health data.**

|  | **Item No.** | **STROBE items** | **Location in manuscript where items are reported** | **RECORD items** | **Location in manuscript where items are reported** |
|---|---|---|---|---|---|
| **Title and abstract** |  |  |  |  |  |
|  | 1 | (a) Indicate the study’s design with a commonly used term in the title or the abstract (b) Provide in the abstract an informative and balanced summary of what was done and what was found | (a) Abstract – cohort study<br>(b) Abstract methods and results | RECORD 1.1: The type of data used should be specified in the title or abstract. When possible, the name of the databases used should be included.<br>RECORD 1.2: If applicable, the geographic region and timeframe within which the study took place should be reported in the title or abstract.<br>RECORD 1.3: If linkage between databases was conducted for the study, this should be clearly stated in the title or abstract. | RECORD 1.1 – EHR stated in title/abstract; CRIS and LDN named in the abstract/methods.<br>RECORD 1.2 – Lambeth, London UK and 2012-2024 stated in the abstract<br>RECORD 1.3 – Linkage stated in the title and abstract. |
| **Introduction** |  |  |  |  |  |
| Background rationale | 2 | Explain the scientific background and rationale for the investigation being reported | Y – Introduction |  |  |
| Objectives | 3 | State specific objectives, including any prespecified hypotheses | Y – Introduction, aims, hypothesis stated and described in figure |  |  |
| **Methods** |  |  |  |  |  |
| Study Design | 4 | Present key elements of study design early in the paper | Y – Aim, data source, exposure and outcome |  |  |
| Setting | 5 | Describe the setting, locations, and relevant dates, including periods of recruitment, exposure, follow-up, and data collection | Y – Methods, Data Sources/Cohort |  |  |
| Participants | 6 | *(a) Cohort study* - Give the eligibility criteria, and the sources and methods of selection of participants. Describe methods of follow-up<br>*Case-control study* - Give the eligibility criteria, and the sources and methods of case ascertainment and control selection. Give the rationale for the choice of cases and controls<br>*Cross-sectional study* - Give the eligibility criteria, and the sources and methods of selection of participants<br>*(b) Cohort study* - For matched studies, give matching criteria and number of exposed and unexposed<br>*Case-control study* - For matched studies, give matching criteria and the number of controls per case | Y – Methods, Cohort (eligibility, data sources, exclusions and follow-up window)<br>Also definition of analytic groups, how defined. | RECORD 6.1: The methods of study population selection (such as codes or algorithms used to identify subjects) should be listed in detail. If this is not possible, an explanation should be provided.<br>RECORD 6.2: Any validation studies of the codes or algorithms used to select the population should be referenced. If validation was conducted for this study and not published elsewhere, detailed methods and results should be provided.<br>RECORD 6.3: If the study involved linkage of databases, consider use of a flow diagram or other graphical display to demonstrate the data linkage process, including the number of individuals with linked data at each stage. | RECORD 6.1 – Y, Methods Cohort + Supplementary Algorithm provides code list<br>RECORD 6.2 –<br>RECORD 6.3 – Linkage described and referenced; no flow diagram |
| Variables | 7 | Clearly define all outcomes, exposures, predictors, potential confounders, and effect modifiers. Give diagnostic criteria, if applicable. | Y – Methods, supplementary table | RECORD 7.1: A complete list of codes and algorithms used to classify exposures, outcomes, confounders, and effect modifiers should be provided. If these cannot be reported, an explanation should be provided. | Y – Supplementary table and reference to spreadsheet of codes for Charlson |
| Data sources/ measurement | 8 | For each variable of interest, give sources of data and details of methods of assessment (measurement).<br>Describe comparability of assessment methods if there is more than one group | Y – Methods, Data Sources, outcome |  |  |
| Bias | 9 | Describe any efforts to address potential sources of bias | Y Causal Model and Appendix 1 |  |  |
| Study size | 10 | Explain how the study size was arrived at | Y – available cohort size after eligibility determined study size without prior power calculation |  |  |
| Quantitative variables | 11 | Explain how quantitative variables were handled in the analyses. If applicable, describe which groupings were chosen, and why | Y – Methods, nalysis |  |  |
| Statistical methods | 12 | (a) Describe all statistical methods, including those used to control for confounding<br>(b) Describe any methods used to examine subgroups and interactions<br>(c) Explain how missing data were addressed<br>(d) *Cohort study* - If applicable, explain how loss to follow-up was addressed<br>*Case-control study* - If applicable, explain how matching of cases and controls was addressed<br>*Cross-sectional study* - If applicable, describe analytical methods taking account of sampling strategy<br>(e) Describe any sensitivity analyses | Y –<br>(a)Methods, analysis<br>(b)Methods, analysis, evaluation<br>(c)Methods, missing data<br>(d)None in main study, as selected on basis of at least 12m follow-up<br>(e)Methods, evaluation (and results) |  |  |
| Data access and cleaning methods |  | .. |  | RECORD 12.1: Authors should describe the extent to which the investigators had access to the database population used to create the study population.<br>RECORD 12.2: Authors should provide information on the data leaning methods used in the study. | RECORD 12.1 – Methods<br>RECORD 12.2 – Data-cleaning via rstudio |
| Linkage |  | .. |  | RECORD 12.3: State whether the study included person-level, institutional-level, or other data linkage across two or more databases. The methods of linkage and methods of linkage quality evaluation should be provided. | RECORD 12.3 – stated individual-level. Papers provided for greater detail |
| **Results** |  |  |  |  |  |
| Participants | 13 | (a) Report the numbers of individuals at each stage of the study (*e.g.*, numbers potentially eligible, examined for eligibility, confirmed eligible, included in the study, completing follow-up, and analysed)<br>(b) Give reasons for non-participation at each stage.<br>(c) Consider use of a flow diagram | a) Results, flow-chart<br>b) Results, flow-chart<br>c) Yes | RECORD 13.1: Describe in detail the selection of the persons included in the study (*i.e.,* study population selection) including filtering based on data quality, data availability and linkage. The selection of included persons can be described in the text and/or by means of the study flow diagram. | Partial – Methods, Cohort describes filtering by GP registration, CRIS window and opt-out due to data availability. Non-included are not known due to data extraction methods |
| Descriptive data | 14 | (a) Give characteristics of study participants (*e.g.*, demographic, clinical, social) and information on exposures and potential confounders<br>(b) Indicate the number of participants with missing data for each variable of interest<br>(c) *Cohort study* - summarise follow-up time (*e.g.*, average and total amount) | a) Results, Cohort and table<br>b) missing data ‘unknown’.<br>b) Study explicitly follow to 12 months post-diagnosis |  |  |
| Outcome data | 15 | *Cohort study* - Report numbers of outcome events or summary measures over time<br>*Case-control study* - Report numbers in each exposure category, or summary measures of exposure<br>*Cross-sectional study* - Report numbers of outcome events or summary measures | Y – Results |  |  |
| Main results | 16 | (a) Give unadjusted estimates and, if applicable, confounder-adjusted estimates and their precision (e.g., 95% confidence interval). Make clear which confounders were adjusted for and why they were included<br>(b) Report category boundaries when continuous variables were categorized<br>(c) If relevant, consider translating estimates of relative risk into absolute risk for a meaningful time period | a) Table 3<br>b) NA<br>c) NA |  |  |
| Other analyses | 17 | Report other analyses done—e.g., analyses of subgroups and interactions, and sensitivity analyses | Sensitivity analyses reported |  |  |
| **Discussion** |  |  |  |  |  |
| Key results | 18 | Summarise key results with reference to study objectives | Y – Discussion |  |  |
| Limitations | 19 | Discuss limitations of the study, taking into account sources of potential bias or imprecision. Discuss both direction and magnitude of any potential bias | Y – Discussion and Strengths and Limitations | RECORD 19.1: Discuss the implications of using data that were not created or collected to answer the specific research question(s). Include discussion of misclassification bias, unmeasured confounding, missing data, and changing eligibility over time, as they pertain to the study being reported. | Partial |
| Interpretation | 20 | Give a cautious overall interpretation of results considering objectives, limitations, multiplicity of analyses, results from similar studies, and other relevant evidence | Y – Discussion and Conclusion |  |  |
| Generalisability | 21 | Discuss the generalisability (external validity) of the study results | Y – Strengths and Limitations |  |  |
| **Other Information** |  |  |  |  |  |
| Funding | 22 | Give the source of funding and the role of the funders for the present study and, if applicable, for the original study on which the present article is based | Y – funding section |  |  |
| Accessibility of protocol, raw data, and programming code |  | .. |  | RECORD 22.1: Authors should provide information on how to access any supplemental information such as the study protocol, raw data, or programming code. | Partial – Supplementary Code Lists are referenced. |

\*Reference: Benchimol EI, Smeeth L, Guttmann A, Harron K, Moher D, Petersen I, Sørensen HT, von Elm E, Langan SM, the RECORD Working Committee.  The REporting of studies Conducted using Observational Routinely-collected health Data (RECORD) Statement.  *PLoS Medicine* 2015; in press.
\*Checklist is protected under Creative Commons Attribution (CC BY) license.

## References

1. McGettigan S, Curtin D, O’Mahony D. Deprescribing in cognitively vulnerable older people: development and validation of STOPPCog criteria. Age and ageing. 2025;54(2).

2. Sakiris MA, Sawan M, Hilmer SN, Awadalla R, Gnjidic D. Prevalence of adverse drug events and adverse drug reactions in hospital among older patients with dementia: A systematic review. British Journal of Clinical Pharmacology. 2021;87(2):375–85.

3. Hasselmo ME, Sarter M. Modes and Models of Forebrain Cholinergic Neuromodulation of Cognition. Neuropsychopharmacology. 2011;36(1):52–73.

4. Bishara D, Perera G, Harwood D, Taylor D, Sauer J, Stewart R, et al. The anticholinergic effect on cognition (AEC) scale—Associations with mortality, hospitalisation and cognitive decline following dementia diagnosis. International Journal of Geriatric Psychiatry. 2020;35(9):1069–77.

5. Bishara D, Davis K, Mueller C, Dzahini O, Funnell N, Sauer J, et al. Anticholinergic drugs and clinical outcomes in older people with and without dementia-A systematic Review. medRxiv. 2025:2025.03.14.25323976.

6. Bishara D, Scott C, Stewart R, Taylor D, Harwood D, Codling D, et al. Safe prescribing in cognitively vulnerable patients: the use of the anticholinergic effect on cognition (AEC) tool in older adult mental health services. BJPsych Bulletin. 2020;44(1):26–30.

7. NICE. Dementia: assessment, management and support for people living with dementia and their carers. https://www.nice.org.uk/guidance/ng97: National Institute for Health and Care Excellence, 2018.

8. Perera G, Broadbent M, Callard F, Chang C-K, Downs J, Dutta R, et al. Cohort profile of the South London and Maudsley NHS Foundation Trust Biomedical Research Centre (SLaM BRC) case register: current status and recent enhancement of an electronic mental health record-derived data resource. BMJ Open. 2016;6(3):e008721.

9. Davis KAS, Mueller C, Ashworth M, Broadbent M, Jewel A, Molokhia M, et al. What gets recorded, counts: dementia recording in primary care compared with a specialist database. Age and ageing. 2021;50(6):2206–13.

10. Ashworth M, Durbaba S, Whitney D, Crompton J, Wright M, Dodhia H. Journey to multimorbidity: longitudinal analysis exploring cardiovascular risk factors and sociodemographic determinants in an urban setting. BMJ Open. 2019;9(12):e031649.

11. Schnier C, Wilkinson T, Orton C, North L, Rochford R, Sudlow C. The Secure Anonymised Information Linkage databank Dementia e-cohort (SAIL-DeC). International Journal of Population Data Science. 2019;4(3).

12. Charlson ME, Pompei P, Ales KL, MacKenzie CR. A new method of classifying prognostic comorbidity in longitudinal studies: development and validation. Journal of chronic diseases. 1987;40(5):373–83.

13. Rothbard S, Etheridge JC, Murray EJ. A Tutorial on Applying the Difference-in-Differences Method to Health Data. Current Epidemiology Reports. 2024;11(2):85–95.

14. Zeileis A. Econometric Computing with HC and HAC Covariance Matrix Estimators. Journal of Statistical Software. 2004;11(10):1–17.

15. Bishara D, Harwood D, Sauer J, Taylor DM. Anticholinergic effect on cognition (AEC) of drugs commonly used in older people. International Journal of Geriatric Psychiatry. 2017;32(6):650–6.

16. Maltais A, Simard M, Vedel I, Sirois C. Changes in Polypharmacy and Psychotropic Medication Use After Diagnosis of Major Neurocognitive Disorders: A Population-based Study in Québec, Canada. Alzheimer Disease & Associated Disorders. 2022;36(3):222–9.

17. Gnjidic D, Agogo GO, Ramsey CM, Moga DC, Allore H. The Impact of Dementia Diagnosis on Patterns of Potentially Inappropriate Medication Use Among Older Adults. The Journals of Gerontology: Series A. 2018;73(10):1410–7.

18. Sönnerstam E, Gustafsson M, Lövheim H, Sjölander M. Potentially Inappropriate Medications Pre-and Post-Diagnosis of Major Neurocognitive Disorders Among Older People in Sweden: A Register-Based, 6-Year Longitudinal Study. Drugs & Aging. 2022;39(7):573–85.

19. Barnes TRE, Bishara D, Burns A, Myint PK, Rendora O, Edokpolor Pernia EM, et al. Understanding the medication regimens associated with anticholinergic burden in older people’s mental health services in the UK. BJPsych Open. 2024;10(5):e167.

20. Rapaport P, Bhojwani A, Webster L, Amador S, Muralidhar M, Livingston G. Long-term health conditions and their impact on people with sleep disturbances and dementia. BMC Geriatrics. 2025;25(1):376.

21. Koren T, Fisher E, Webster L, Livingston G, Rapaport P. Prevalence of sleep disturbances in people with dementia living in the community: A systematic review and meta-analysis. Ageing Research Reviews. 2023;83:101782.

22. Alzheimer’s Society. Personal Experiences of the Dementia Journey – The True Picture. https://www.alzheimers.org.uk/get-involved/our-campaigns/reports-briefings: 2024.

23. Falfaly Z, Peterson GM, Bezabhe WM, Salahudeen MS. Concurrent Use of Anticholinergic and Antidementia Medicines in Older Adults with Dementia: A Systematic Review of Prevalence, Predictors and Clinical Outcomes. Medical Sciences. 2026;14(4):426.

24. Orgeta V, Leung P, del-Pino-Casado R, Qazi A, Orrell M, Spector AE, et al. Psychological treatments for depression and anxiety in dementia and mild cognitive impairment. Cochrane Database of Systematic Reviews. 2022(4).

25. Hazan J, Howard R, Isaacs JD. England’s Dementia Diagnosis Landscape: Strengths, Limitations, and Future Directions. International Journal of Geriatric Psychiatry. 2026;41(7):e70236.

26. Royal College of General Practitioners. Royal College of General Practitioners (RCGP) organisational response to the Department of Health & Social Care’s 10 Year Workforce Plan -call for evidence. https://www.rcgp.org.uk/getmedia/c130dfaf-022c-41cf-88dd-a68575ddd806/Department-Health-Social-Care-10-Year-Workforce-Plan-call-for-evidence-response.pdf: 2025.

27. Andrews N, Brooks C, Board M, Fraser S, Latter S, Aplin K, et al. Medicine Optimisation and Deprescribing Intervention Outcomes for Older People with Dementia or Mild Cognitive Impairment: A Systematic Review. Drugs & Aging. 2025;42(4):275–94.

28. Ranallo PA, Tenenbaum JD. Precision Medicine and a Learning Health System for Mental Health. In: Tenenbaum JD, Ranallo PA, editors. Mental Health Informatics: Enabling a Learning Mental Healthcare System. Cham: Springer International Publishing; 2021. p. 1–30.

